# Clinical and Functional Characterization of *OTOF* Variants: Implications for Molecular Diagnosis in the Era of Gene Therapy

**DOI:** 10.64898/2026.12.15.26370452

**Authors:** Daniel Owrang, Mina Zamani, Masoome Alerasool, Aboulfazl Rad, Luis Nicolás Martínez Völter, Niloofar Chamanrou, Anahid Hemmatpour, Michaela A. H. Hofrichter, Karina Lezirovitz, Eunseo Kim, R. Arda Inan, Han Chen, Sajjad Biglari, Oliver Bartsch, Irem Kalay, Friederike Jahnke, Beatriz C. A. Mendes, Hannah Andreae, Marialessandra Curcio, Reagan H C Lee, Mojtaba Safi, Mohammad Doosti, Hasan Badpar, Tahir Atik, Payman Jamali, Farshid Parvini, Ana Cristina Hiromi Hoshino, Robinson Koji Tsuji, Jeanne Oiticica, Nele Christophersen, Nicola Strenzke, Steven Lim Cho Pei, Nilnur Eyerci, Hatice Duzkale, David A. Sweetser, Cynthia C. Morton, Regina Mingroni-Netto, Fritz Benseler, Nils Brose, Thomas Haaf, David Murphy, Henry Houlden, Constantin Cretu, Ehsan Ghayoor Karimiani, Reza Maroofian, Majid Mojarrad, Hamid Galehdari, Tobias Moser, Barbara Vona

## Abstract

**Background:** *OTOF*-associated auditory synaptopathy (DFNB9) is caused by biallelic pathogenic *OTOF* variants. Emerging *OTOF*-targeted therapies underscore the importance of accurate molecular diagnosis, yet interpreting rare variants remains challenging. We aimed to integrate multidimensional evidence to improve *OTOF* variants interpretation.

**Methods:** We recruited 36 unrelated families with biallelic *OTOF* variants through international collaboration and curated 554 (likely) pathogenic *OTOF* variants for regional distribution analysis. Minigene assays, structural mapping, protein stability predictions, and clinical and genetic evidence were used to improve variant classification.

**Results:** We identified 29 distinct *OTOF* variants, including four previously unreported. Minigene assays yielded interpretable results for seven of eight tested variants, six of which demonstrated aberrant splicing. Non-truncating P/LP variants were significantly enriched within C₂C, the C-terminal segment of C₂F, C₂G, and the JM region, collectively harboring 49.0% of variants within 21.7% of the protein sequence. Structural analysis predicted substantial destabilization for two of three selected missense variants. Evidence integration classified 26 variants as (likely) pathogenic and three as variants of uncertain significance.

**Conclusions:** This study expands the *OTOF* variant spectrum and highlights the complementary value of functional analysis, regional variant clustering, structural modeling, and audiological phenotyping for variant interpretation, genetic counseling, and patient selection for *OTOF*-targeted therapies.

**Graphical abstract:** 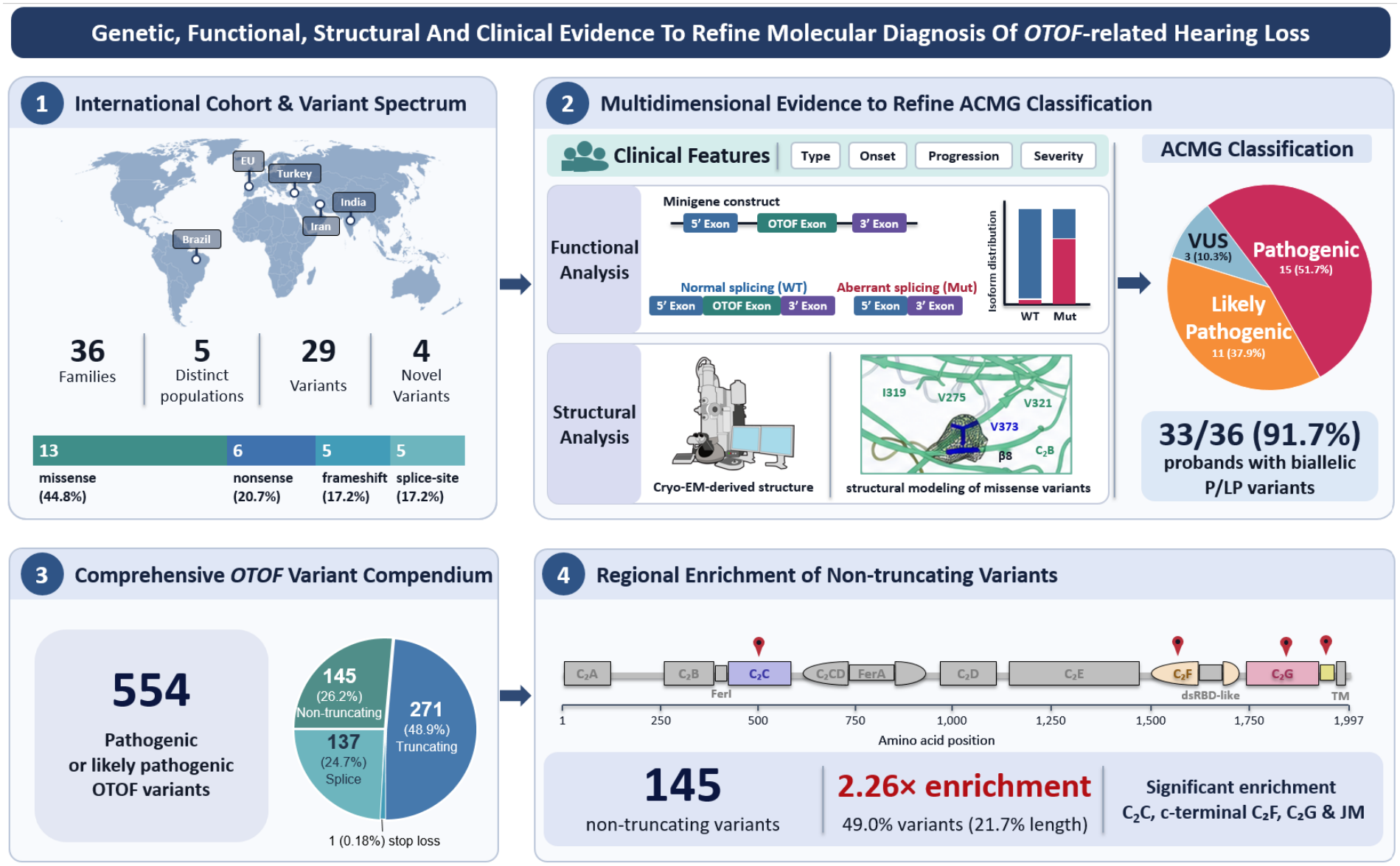

1. An international cohort of 36 unrelated families from five population backgrounds revealed 29 distinct *OTOF* variants, including four previously unreported variants.
2. Integration of genetic and clinical evidence, functional minigene assays, and/or cryo-EM-based structural modeling enabled the classification of 26 variants as pathogenic or likely pathogenic, establishing a molecular diagnosis in 33 of 36 probands (91.7%).
3. A comprehensive compendium of 554 pathogenic and likely pathogenic *OTOF* variants.
4. The analysis of non-truncating variants revealed significant regional enrichment (2.26-fold) within C₂C, the C-terminal segment of C₂F, C₂G, and the juxtamembrane region, providing insights into otoferlin structure-function relationships and informing variant interpretation and patient selection for *OTOF*-targeted therapies.

## Introduction

Hearing loss is the most prevalent human sensory deficit, affecting more than half a billion people worldwide and arising from disruptions at any level of the auditory system (Wilson et al., 2017). Among genetic causes, *OTOF*-associated hearing loss (DFNB9; OMIM: 601071) is distinctive as a presynaptic disorder characterized by failure of precise, high-fidelity synaptic transmission at the inner hair cell (IHC) ribbon synapse (Safieddine et al., 2012; Moser and Starr, 2016). This synapse is uniquely adapted for rapid, sustained neurotransmitter release (Nouvian et al., 2006), a process critically dependent on otoferlin, a large (227 kDa) multi-C_2_-domain membrane protein with a C-terminal transmembrane domain encoded by *OTOF* (Yasunaga et al., 1999) and expressed at high levels in IHCs (Roux et al., 2006).

Otoferlin belongs to the ferlin family of membrane-fusion and repair proteins (Pangršič et al., 2012). It contains eight C_2_ domains (C_2_A–C_2_G), followed by a C-terminal transmembrane domain (Chen et al., 2025). Otoferlin has roles in the synaptic vesicle (SV) cycle of IHCs (Moser and Starr, 2016; Leclère and Dulon, 2023): SV tethering and priming (Pangršič et al., 2012; Vogl et al., 2015), Ca^2+^ sensing for SV fusion (Michalski et al., 2017; Chen et al., 2025), and exocytosis-endocytosis coupling (Jung et al., 2015; Tertrais et al., 2019). Otoferlin interacts with proteins including SNAREs (Roux et al., 2006; Ramakrishnan et al., 2009) and endocytic adapters (Duncker et al., 2013; Jung et al., 2015; Kroll et al., 2020). Pathogenic (P) and likely pathogenic (LP) *OTOF* variants disrupt this synaptic encoding of sound. Notably, missense variants affecting conserved residues within these calcium-binding C_2_ domains are predicted to impair calcium-dependent vesicle fusion and have helped delineate structure-function relationships within the protein (Varga et al., 2006; Strenzke et al., 2016). *OTOF*-associated hearing loss is an auditory synaptopathy (AS) (Moser and Starr, 2016) characterized by absent or abnormal auditory brainstem responses despite preserved otoacoustic emissions. This can cause affected children to pass newborn screening when it is based solely on otoacoustic emissions.

Clinically, DFNB9 typically presents as bilateral, symmetric, congenital or prelingual AS, most often severe to profound (Yasunaga et al., 1999; Vona et al., 2020). Truncating variants usually result in complete loss of function (LoF) and profound deafness, whereas certain missense variants retain partial activity and may lead to milder or progressive phenotypes (Choi et al., 2009; Vona et al., 2020). A subset of patients exhibit temperature-sensitive auditory synaptopathy (TSAS), in which hearing transiently worsens during febrile episodes, commonly associated with missense variants such as p.(Ile515Thr) (Varga et al., 2006), which is thought to alter otoferlin’s conformational stability and the thermosensitivity of SV release (Choi et al., 2009; Strenzke et al., 2016). Diagnosis of AS requires comprehensive audiological phenotyping, which is not routinely performed in all clinical settings, potentially leading to underdiagnosis or misclassification of the auditory phenotype.

Accurate molecular diagnosis of *OTOF*-associated hearing loss is increasingly important for clinical management, particularly given the established efficacy of cochlear implantation (Zheng and Liu, 2020), and the emerging clinical success of *OTOF* gene therapy (Qi et al., 2024; Valayannopoulos et al., 2025), making genetic characterization clinically actionable. By 2020, more than 200 P/LP variants had been reported in *OTOF* (Vona et al., 2020); this number has grown substantially, with databases annotating an increasing number of P/LP variants. However, the mutational spectrum remains incompletely characterized (Vona et al., 2020), especially since *OTOF* is a large gene with 46 exons in its cochlear-expressed transcript (NM_001287489.2). Many reported variants lack functional validation and are classified as variants of uncertain significance (VUS), which cannot be used for diagnosis or clinical decision-making. VUS identified through testing are reported in about 20–40% of individuals; notably, they disproportionately affect individuals from non-European ancestry groups (McEwen et al., 2025).

To address these gaps, this study characterized patients with biallelic *OTOF* variants by integrating genomic, structural, functional, and clinical data. Our multicenter international cohort, recruited over a period of nearly two decades, consists of 36 families with biallelic *OTOF* variants. We describe 29 distinct variants, including four not previously reported in the literature or variant databases. We experimentally investigated the effects of predicted splice-altering variants on pre-mRNA splicing using minigene assays. We also examined the structural context and predicted effects of selected missense variants on otoferlin stability to better understand their potential molecular consequences. We integrated available clinical phenotypes with molecular findings to delineate genotype–phenotype relationships.

## Materials and Methods

### Patient Recruitment

A total of 36 unrelated families with biallelic *OTOF* variants were included. Inclusion required sufficient clinical and genetic data to support an *OTOF*-associated etiology. Patients with biallelic variants classified as P/LP by the hearing loss-adjusted American College of Medical Genetics and Genomics and the Association for Molecular Pathology (ACMG/AMP) guidelines (Oza et al., 2018) and ClinGen Hearing Loss Expert Panel Specifications to the ACMG/AMP Variant Interpretation Guidelines for *OTOF* and *MYO15A* (Hearing Loss Variant Curation Expert Panel, 2022) were included. Cases with VUS were considered if additional evidence supported potential pathogenicity, including segregation data, phenotypic consistency, structural modeling, or functional validation.

Patients were recruited through direct clinician and institutional partnerships, an international clinical and research network that included Genetics Research Center, University of Social Welfare and Rehabilitation Sciences, Tehran, Iran; Institutes of Human Genetics at the University of Würzburg, Johannes Gutenberg University Mainz and the University Medical Center Göttingen, Germany; Hospital das Clínicas da Faculdade de Medicina da Universidade de São Paulo, Brazil; Centro de Pesquisas sobre o Genoma Humano e Células-Tronco, Instituto de Biociências, Universidade de São Paulo, Brazil; the Hear-’n-SEQ project at Harvard Medical School via the Gabriella Miller Kids First Pediatric Research Program, Boston, MA, USA; and Ege University, İzmir, Türkiye. Two participants enrolled via the Otoferlin Patient Registry (ClinicalTrials.gov: NCT05946057, Supplementary Document 1), a self-enrollment platform for data sharing (Vona et al., 2024).

Pure-tone audiometry was used to measure hearing thresholds at 0.25, 0.5, 1, 2, 4, 6, and 8 kHz. Hearing loss severity was classified based on the four-frequency pure-tone average (PTA), calculated from thresholds at 0.5, 1, 2, and 4 kHz in the better-hearing ear, as mild (21–40 dB HL), moderate (41–70 dB HL), severe (71–95 dB HL), or profound (>95 dB HL). For patients without available PTA measurements, hearing loss severity was recorded according to the clinical classification provided by the referring clinicians.

### Genetic Analyses

Genomic DNA was extracted from peripheral blood leukocytes using established protocols. Genetic analyses were conducted using multiple approaches corresponding to technological advances over the study period.

Exome sequencing was performed in 27 families using an Illumina sequencing platform. Sequencing reads were aligned to the GRCh38 reference genome using BWA version 0.7.17, and variants were called using GATK version 4.2 following best-practices workflows. Clinical exome sequencing was performed in families 15 and 35 using the TruSight One Sequencing Panel from Illumina, which provides coverage of clinically relevant genes, including those associated with hearing loss. Genome sequencing was conducted in families 9 and 34 using the TruSeq Nano DNA High Throughput Library Prep Kit, with a mean coverage of 30×, and the analysis followed the same bioinformatics pipeline as that for exome sequencing. The resulting VCF files were uploaded to the seqr platform (Pais et al., 2022) for analysis and interpretation.

Multigene panel sequencing was performed in family 13 using the Resonate program panel, targeting 251 genes associated with hereditary hearing loss, including 4,135 exons and genomic regions, along with 37 mitochondrial genes. Direct Sanger sequencing was employed in families 7, 8, 23, and 26, which were analyzed prior to the availability of next-generation sequencing technologies. For these families, all 46 coding exons, along with their flanking intronic regions, were amplified by PCR and sequenced bidirectionally to ensure complete coverage and accuracy.

Candidate variants were validated and tested for familial segregation by Sanger sequencing in 20 families where additional family members’ DNA was available.

### Variant Filtering and Classification

Variants were filtered and prioritized assuming autosomal recessive inheritance from pedigrees. The strategy used three criteria to identify deleterious variants. First, variants were evaluated by inheritance pattern, focusing on homozygous and compound heterozygous variants. Second, population frequency was a key filter, retaining only variants with minor allele frequency below 0.005 and no homozygous individuals in the gnomAD (v4.1.0) and Iranome databases. Third, functional consequences were assessed, prioritizing variants predicted to have a significant impact, including nonsynonymous, predicted splice-site-altering, and frameshift variants that alter the reading frame.

Multiple lines of evidence were assessed to prioritize missense variants in accordance with the ACMG/AMP Guidelines. To meet the PP3 criterion, variants required a CADD score ≥25 and/or REVEL >0.7 or a damaging prediction by ≥5 of 6 algorithms (MutationTaster, FATHMM, REVEL, SIFT, PolyPhen-2, CADD) (Oza et al., 2018). Concordant predictions from multiple computational tools were considered collectively as computational evidence rather than as independent lines of evidence for pathogenicity. Conservation was evaluated using phyloP scores. Splicing impact was predicted using MaxEntScan, NNSPLICE, SpliceSiteFinder-like, GeneSplicer via Alamut Visual Plus v1.12 (≥10% splice strength reduction), SpliceAI (Δ score thresholds ≥0.2, ≥0.5, ≥0.8), and AbSplice (thresholds ≥0.01, ≥0.05, ≥0.2) for low, moderate, and high impact (Jaganathan et al., 2019; Wagner et al., 2023). Candidate variants were cross-referenced against ClinVar (Landrum et al., 2014), Deafness Variation Database (DVD v9.0) (Azaiez et al., 2018), and Human Gene Mutation Database (HGMD Professional 2023.4) (Stenson et al., 2020). All variants were described according to HGVS nomenclature using reference transcript NM_001287489.2 (GRCh38). Variants were classified according to the variant interpretation recommendations for *OTOF* and *MYO15A* (Version 1.0), except for the PM1 criterion. We applied PM1 selectively after expert evaluation of regional variant distribution and available structural and functional evidence supporting the functional importance of the affected protein region.

### Structural Analysis

Full-length human otoferlin (canonical isoform, Q9HC10, residues 1-1997) was expressed and purified from Sf9 insect cells, and its nanodisc-bound cryo-electron microscopy (cryo-EM) map was reconstructed at a global resolution of ∼2.63 Å (Babai et al., 2026). Patient-associated otoferlin missense variants were mapped onto the cryo-EM-derived model in UCSF ChimeraX 1.10. The potential fold-destabilizing effect (ΔΔG) of each patient substitution was predicted using the experimental structure and ThermoMPNN (Dieckhaus et al., 2024). Protein domain assignments throughout this study follow the updated structural nomenclature of otoferlin (Cretu et al., 2026) and may therefore differ from those used in earlier publications.

### Functional Validation: Minigene Splicing Assays

For selected variants predicted to affect splicing, functional validation was performed using minigene assays, as previously described (Andreae et al., 2025). Genomic fragments spanning the relevant exon and flanking intronic sequences were cloned into the pET01 vector (primers used in the minigene assays are listed in Supplementary Table S1). Wild-type (WT) and mutant (Mut) constructs were transfected into HCT116 cells (ATCC). Empty vector and non-transfected cells served as controls. After 48 hours, RNA was extracted, reverse-transcribed to cDNA, and PCR products spanning splicing junctions were analyzed by agarose gel electrophoresis and Sanger sequencing. Relative splice isoform abundance was estimated by fragment analysis using the 3730xl DNA Analyzer (Applied Biosystems, Waltham, MA, USA). The relative abundance of each splice isoform was calculated by dividing its fluorescence peak area by the sum of peak areas corresponding to all detected splice isoforms within the respective sample. Fragment peaks differing by one or two nucleotides and corresponding to the same splice isoform were grouped for quantification. Experiments were performed in three independent replicates, and the reported percentages represent mean relative splice isoform abundances across replicates. Fragment analysis was performed using an injection time of 2 seconds, an injection voltage of 6 kV, a run time of 55 min, and a run voltage of 6 kV. Data were analyzed using GeneMapper 5 Software (Applied Biosystems, Waltham, MA, USA).

### Statistical Analysis

Data completeness was calculated for all clinical variables. A systematic literature search in PubMed identified all previously reported *OTOF* variants published up to August 2025. In addition, all *OTOF* variants recorded in ClinVar and the DVD as of 4 November 2026, and in the Leiden Open Variation Database (LOVD) (Fokkema et al., 2021) as of 21 February 2026, were retrieved. Variants classified as P/LP in the literature, public variant databases, or the present study were compiled into a non-redundant variant compendium (Supplementary Table S3) and grouped according to their molecular consequences. Missense variants in *OTOF* were also retrieved from gnomAD v4.1.0 to characterize population variation.

Regional enrichment of non-truncating and protein-truncating P/LP variants was assessed separately across all 22 protein segments using one-sided exact binomial tests, comparing the observed number of variants within each region with the number expected under a uniform distribution proportional to region length (amino acid count). Segments were defined by amino-acid boundaries (Babai et al., 2026): C₂A 1–119, C₂B 252–381, FerI 390–410, C₂C 415– 577, C₂CD 607–722 and 839–918 (interrupted by FerA, 723–838), C₂D 957–1096, C₂E 1130–1461, C₂F 1490–1611 and 1674–1712 (interrupted by dsRBD-like, 1612–1673), C₂G 1730– 1915, JM 1916–1960, and TM 1961–1983. Inter-domain linkers were analyzed as separate segments (22 segments in total); residues 382–389 and 411–414, which lie between C₂B, FerI, and C₂C, were assigned to the FerI segment. Variants were assigned to segments by their first affected residue. Enrichment was expressed as the observed-to-expected ratio, with exact 95% confidence intervals calculated using the Clopper–Pearson method. The same framework was applied to gnomAD missense variants to assess regional depletion, using one-sided tests for fewer variants than expected. For analyses involving multiple domain-level comparisons, *P*-values were adjusted using the Benjamini–Hochberg procedure (across all 22 segments for Figure 2). Nominal (unadjusted) *P*-values are reported for individual enrichment tests, whereas adjusted P-values are reported for multiple comparisons.

To directly compare the regional distributions of non-truncating and protein-truncating variants, Pearson’s chi-square statistic was calculated using a 2 × 22 contingency table, with statistical significance estimated by Monte Carlo simulation (100,000 replicates, conditional on fixed marginal totals). Segment-specific differences between variant classes were assessed using two-sided Fisher’s exact tests, with *P*-values adjusted across all 22 comparisons using the Benjamini–Hochberg procedure. The distribution of cohort missense variants within significantly enriched regions was summarized descriptively because the cohort and compendium were not independent datasets.

Fisher’s exact test was used to assess associations between hearing loss severity and variant type or zygosity. Statistical significance was defined as *P* < 0.05 for unadjusted analyses and adjusted *P* < 0.05 for multiple comparisons.

## Results

### Cohort Overview

The cohort included 36 families (Figure 1A) representing five population backgrounds: 27 Iranian (75.0%), three Turkish (8.3%), three European (8.3%), two Brazilian (5.6%), and one Indian (2.8%). Consanguinity was reported in 31 (88.6%) of 35 families with data. The cohort had 17 males (47.2%) and 19 females (52.8%). Data completeness varied across clinical parameters (Figure 1B): age of onset, hearing loss type and severity (72.2%, 26/36), audiometric configuration (27.8%, 10/36), laterality and progression status (63.9%, 23/36), patient-reported temperature sensitivity (61.1%, 22/36), family history (83.3%, 30/36), and hearing rehabilitation (58.3%, 21/36).

**Figure 1.**
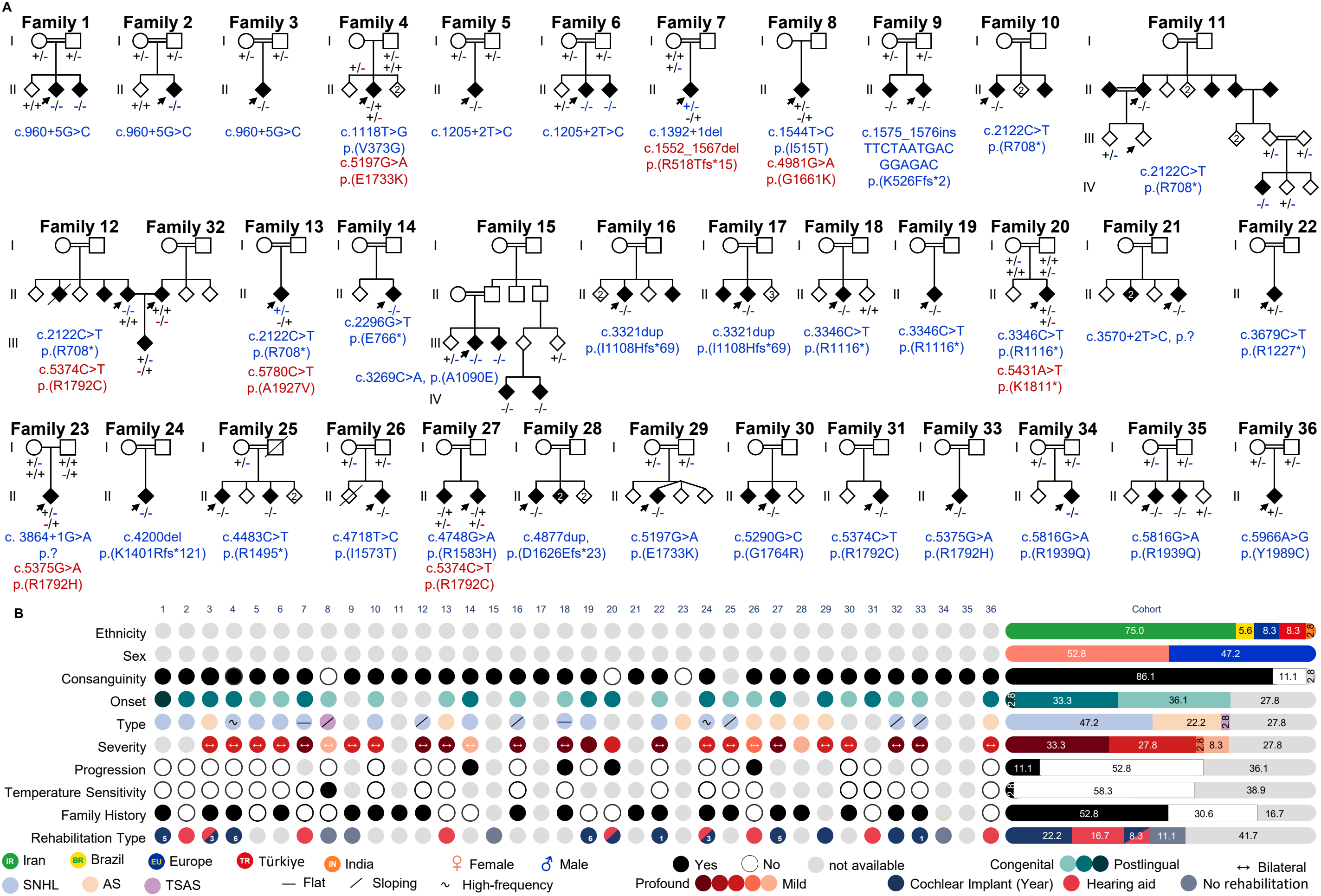
Pedigrees, molecular findings, and clinical characteristics of families with OTOF-related hearing loss. **(A)** Pedigrees of families harboring biallelic *OTOF* variants. Squares and circles represent males and females, respectively. Filled symbols indicate affected individuals, open symbols indicate unaffected individuals, and arrows indicate probands. Double horizontal lines denote consanguineous unions. Genotypes are indicated below the corresponding individuals (+, wild-type allele; −, variant allele). Distinct variants in compound heterozygous individuals are indicated in blue and red. **(B)** Overview of the cohort’s demographic and clinical characteristics, including ethnicity, sex, consanguinity, age at onset, hearing loss type and severity, progression, temperature sensitivity, family history, and hearing rehabilitation. Colors and symbols indicate the respective clinical categories, with gray representing unavailable data. Horizontal stacked bars on the right summarize the percentage distribution of each characteristic across the cohort. Numbers within cochlear implant symbols indicate age at implantation in years. AS, auditory synaptopathy; SNHL, sensorineural hearing loss; TSAS, temperature-sensitive auditory synaptopathy

**Figure 2.**
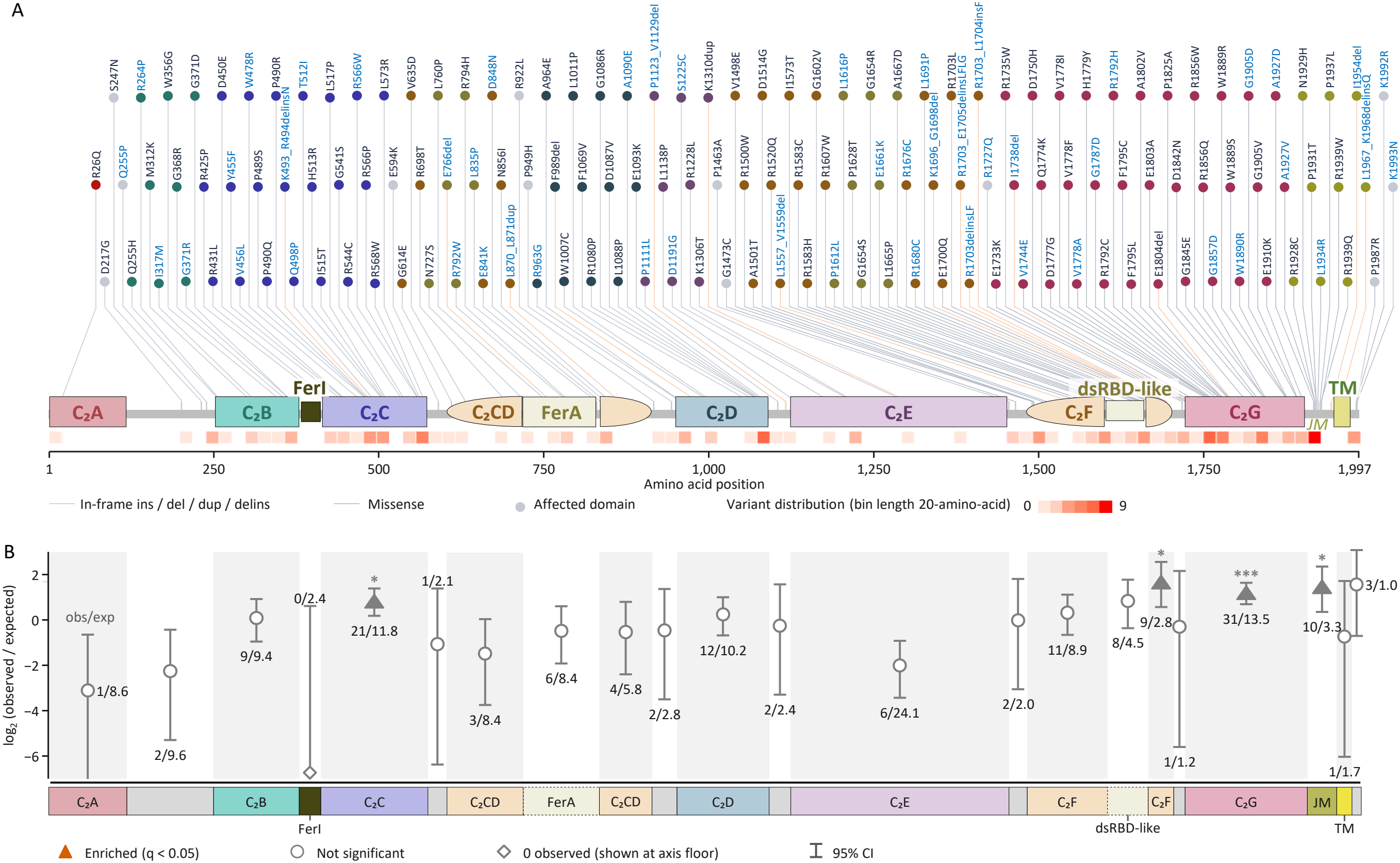
Distribution of non-truncating variants across the OTOF protein. **(A)** Schematic of the OTOF protein (1,997 amino acids) with its domain architecture (C₂A, C₂B, FerI (Ferlin I), C₂C, C₂CD, FerA, C₂D, C₂E, C₂F, dsRBD-like (double-stranded RNA-binding domain), C₂G, juxtamembrane region [JM], and transmembrane domain [TM]). The C₂CD and C₂F domains are each interrupted by an inserted domain (FerA and dsRBD-like, respectively) and are therefore shown as two separate segments, one on each side of the insertion. Lollipops mark the position of each reported non-truncating variant, and their colors correspond to the affected domain. Grey lines connect variants to their positions (missense), and orange lines connect variants to their positions (in-frame insertions, deletions, duplications, and delins). Variants in bold black text have been reported in patients in the literature. Variants in blue bold type are annotated as (likely) pathogenic in ClinVar and/or DVD. The heatmap below the protein schematic shows variant density in 20-amino-acid bins (scale 0 to 9 variants per bin). The x-axis shows amino acid position. **(B)** Observed versus expected distribution of non-truncating *OTOF* variants across protein segments. Rectangle widths in the domain strip are proportional to segment length. Points show log₂(observed/expected) for N = 145 unique variants; expected counts are proportional to segment length. Vertical bars: exact 95% confidence intervals (Clopper–Pearson). Filled triangles pointing up: significant enrichment (exact one-sided binomial test, Benjamini–Hochberg q < 0.05); open circles: not significant; open diamond: no variant observed (ratio 0, plotted at the axis floor). * q < 0.05, *** q < 0.001. Numbers give observed/expected counts. C₂CD and C₂F are each interrupted by an inserted domain (FerA and dsRBD-like) and are shown as two segments each.

### Clinical Phenotype

Among 26 patients with available onset data, 13 (50.0%) had congenital onset, 12 (46.2%) had prelingual onset, and one (3.8%) had postlingual onset. Of the 26 patients with available data on hearing impairment type, eight (30.8%) had an explicit diagnosis of AS, one (3.8%) had TSAS, and 17 (65.4%) were diagnosed clinically with sensorineural hearing loss (SNHL). No patient had syndromic hearing loss. Across 26 patients with available severity data, hearing loss ranged from mild to profound: three (11.5%) had mild, one (3.8%) had moderate-to-profound, 10 (38.5%) had severe, and 12 (46.2%) had profound hearing loss. Overall, 23 of 26 patients (88.5%) had hearing loss classified as moderate-to-profound, severe, or profound.

All 23 patients with laterality data had bilateral hearing loss. In the 10 patients with audiometric configuration data, two (20.0%) had flat, six (60.0%) sloping, and two (20.0%) high-frequency configurations. Four of 23 patients (17.4%) showed progressive hearing loss on longitudinal audiometry.

For the 21 patients with available hearing rehabilitation data, eight (38.1%) underwent cochlear implantation only, six (28.6%) used hearing aids only, three (14.3%) received both interventions, and four (19.0%) received no intervention. Speech development outcomes were not systematically documented, precluding a comparative assessment of rehabilitation outcomes. All families reported unremarkable prenatal periods.

### Molecular Findings

We identified 29 distinct *OTOF* variants (Table 1, Supplementary Table S2), of which four (13.8%) variants (c.1118T>G, p.(Val373Gly); c.1205+2T>C, r.(1046_1205del), p.(Glu349Glyfs*20); c.1575_1576insTTCTAATGACGGAGAC, p.(Lys526Phefs*2); c.4200del (p.(Lys1401Argfs*121)) were not previously reported as P/LP in the literature or major variant databases, including ClinVar, HGMD, gnomAD, or DVD. Across 36 families, homozygous variants were identified in 29 probands (80.6%), while compound heterozygous genotypes were identified in seven (19.4%). Segregation analysis in all 20 families with available familial DNA supported autosomal recessive inheritance with concordant segregation. No statistically significant association was detected between hearing loss severity and variant zygosity (homozygous versus compound heterozygous; Fisher’s exact test, *P* = 0.68) or variant type (truncating versus missense; Fisher’s exact test, *P* = 0.52).

**Table 1.**
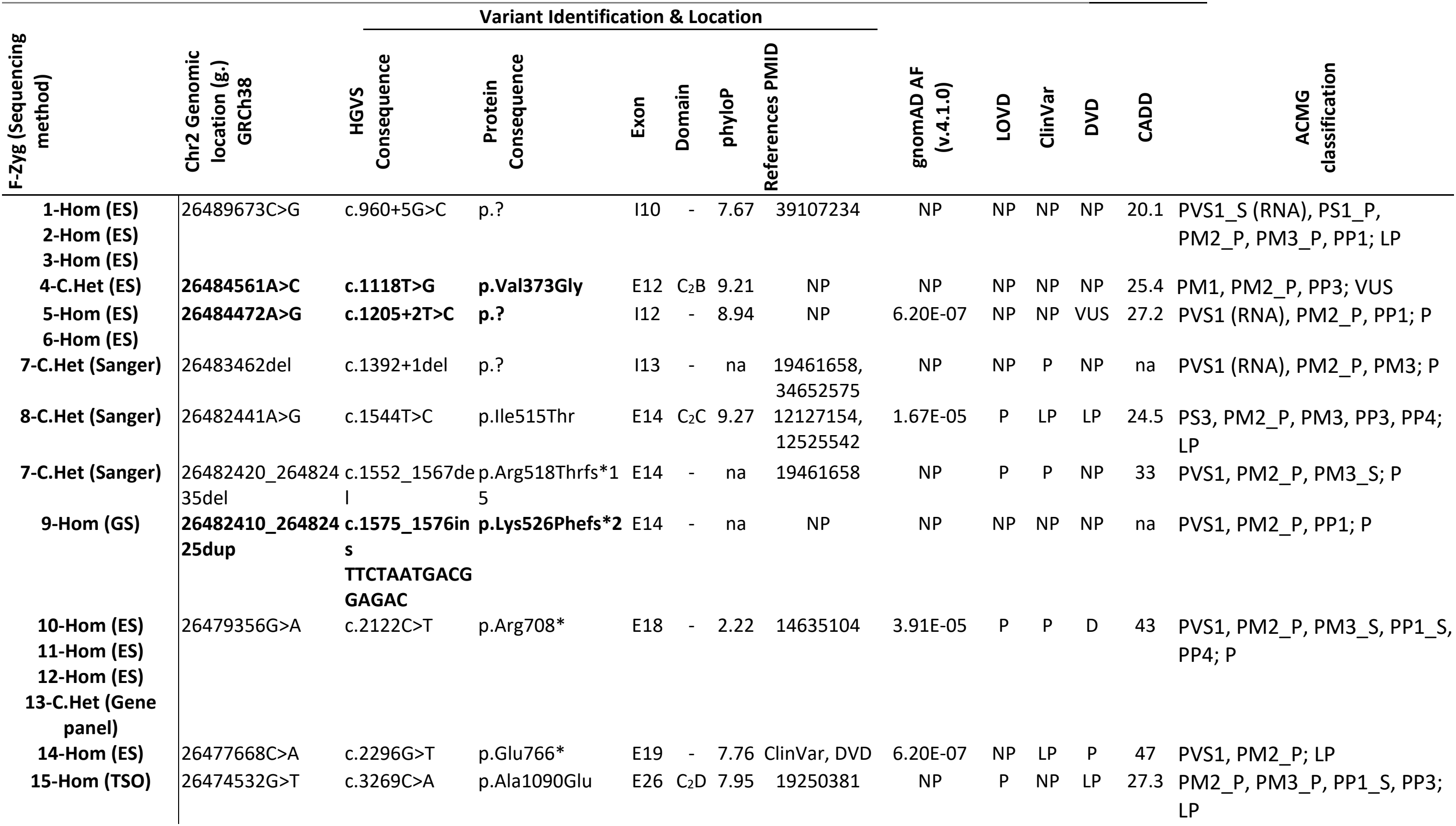
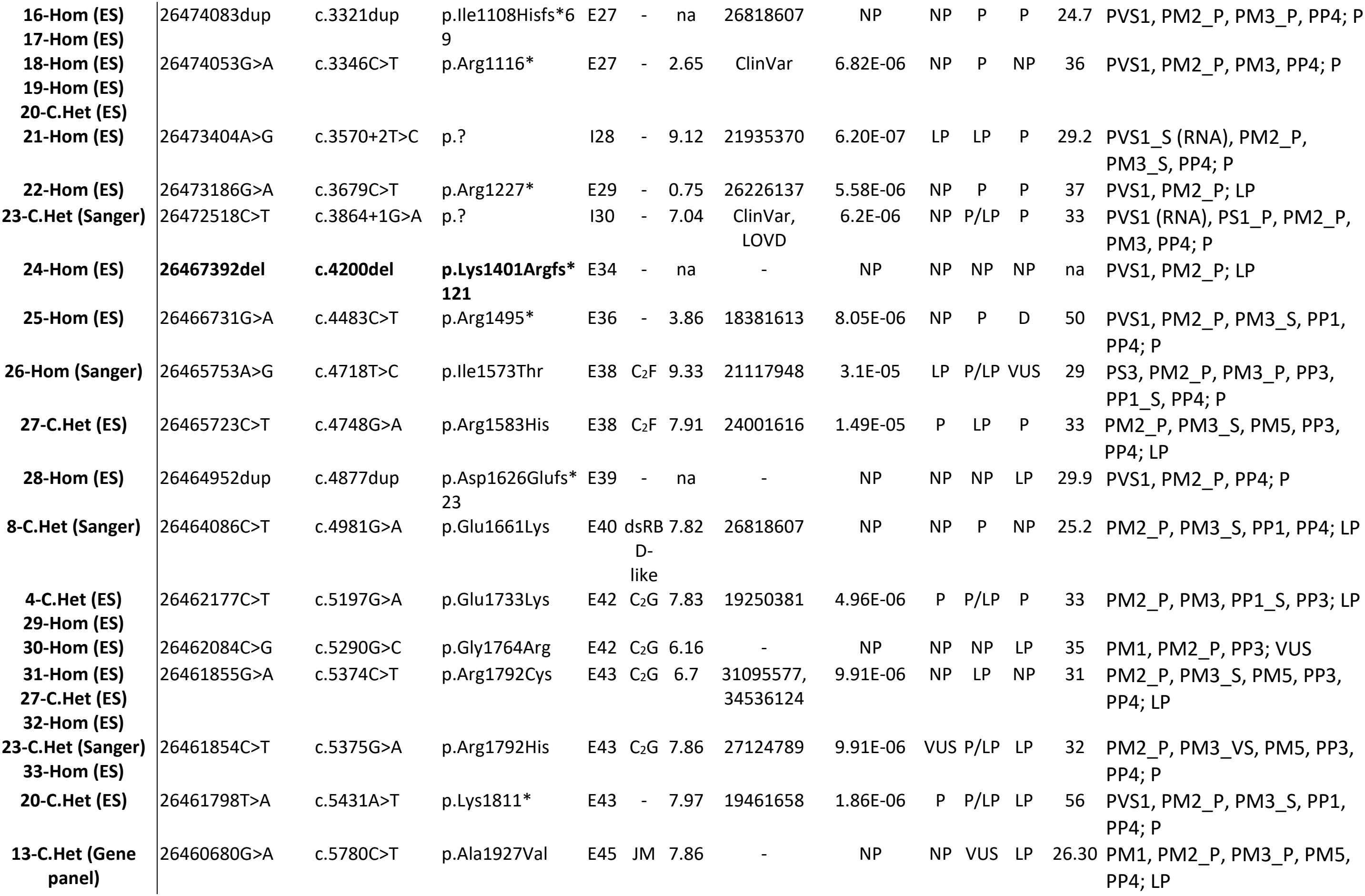
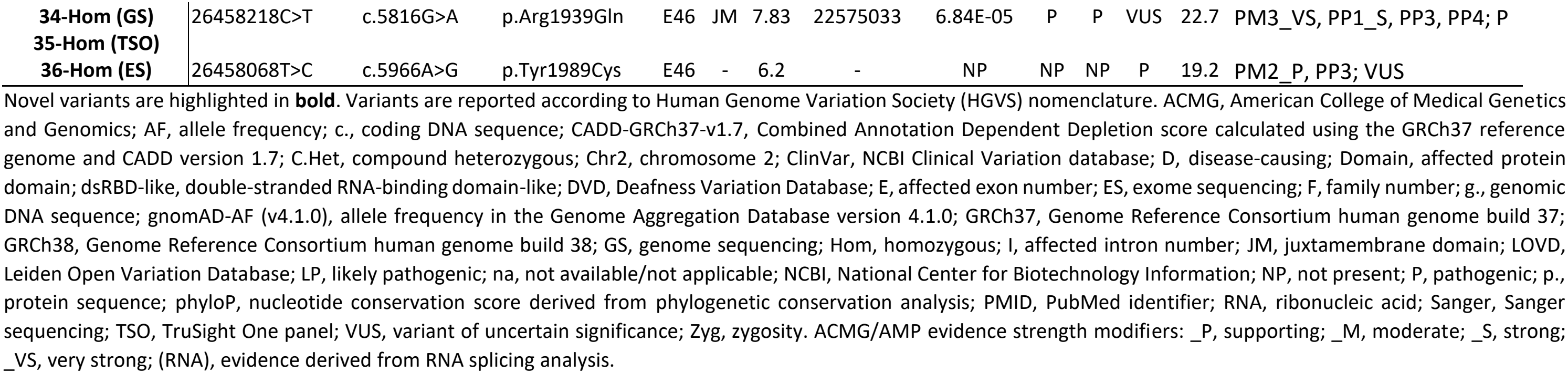
***OTOF* variants described in this cohort**

Progressive hearing loss was reported in four patients (families 14, 18, 20, and 26), representing 17.4% (4/23) of patients with available progression data. Three patients had homozygous variants, and one had compound heterozygous variants. Three patients harbored biallelic nonsense variants, whereas one had a homozygous missense variant. Notably, p.(Arg1116*) was identified in two of the four patients with progressive hearing loss. However, the limited number of progressive cases precluded robust conclusions regarding associations between progression and variant type, position, or zygosity. Variant types included 13 missense (44.8%), six nonsense (20.7%), five frameshift (17.2%), and five intronic splice-site (17.2%).

### Regional Distribution of *OTOF* Variants

A comprehensive compendium of 554 distinct *OTOF* P/LP variants was curated from the literature, public variant databases (ClinVar, DVD, and LOVD), and the present study, comprising 145 non-truncating, 271 protein-truncating, 137 splice, and one stop-loss variant (Supplementary Table S3). Analysis of the regional distribution of non-truncating variants across 22 protein segments (Figure 2A, B) revealed significant enrichment within C₂C (21 observed vs. 11.8 expected; q = 0.040), the C-terminal segment of C₂F following the dsRBD-like insertion (9 vs. 2.8; q = 0.017), C₂G (31 vs. 13.5; q = 0.00021), and the juxtamembrane (JM) region (10 vs. 3.3; q = 0.017). Collectively, these regions harbored 71 of the 145 non-truncating variants (49.0%) while accounting for only 21.7% of the protein sequence, corresponding to a 2.26-fold enrichment relative to their combined length. Seven of the 13 missense variants (53.8%) identified in our cohort were located within these regions. Analysis of rare missense variants from gnomAD v4.1.0 (Supplementary Table S4) revealed significant depletion within the C₂G domain relative to the expected distribution based on protein region length.

None of the 22 protein segments showed significant enrichment of protein-truncating variants following multiple-testing correction. Direct comparison of the regional distributions of non-truncating and protein-truncating variants revealed a significant difference. Segment-level comparisons identified a significantly higher proportion of non-truncating variants within the C-terminal segment of C₂F and C₂G, and a lower proportion within C₂E.

### Population Frequency and Computational Predictions

All variants were rare or absent in population databases with no reported homozygous individuals (Supplementary Table S2). The highest global allele frequency in gnomAD v4.1.0 was 6.84 × 10⁻⁵ for c.5816G>A, which also exhibited the highest population-specific allele frequency (1.02 × 10⁻³ in the East Asian population). All variants were absent from both Iranome and ABraOM (Arquivo Brasileiro Online de Mutações) databases. Computational predictions consistently indicated potentially deleterious effects for all 13 missense variants.

All achieved CADD Phred scores ≥25 except c.5966A>G (score 19.2), c.5816G>A (score 22.7), and c.1544T>C (score 24.5). PolyPhen-2 classified all as ’probably damaging’; SIFT predicted 12 of 13 missense variants to be deleterious. Overall, 10 missense variants (76.9%) were unanimously predicted to be deleterious by all six tools (CADD, PolyPhen-2, SIFT, MutationTaster, FATHMM, REVEL); two more were also predicted to be deleterious by five of six tools (Supplementary Table S2). Phylogenetic conservation (phyloP) showed high conservation (>7.5) across most missense variant positions.

Furthermore, *in silico* predictions identified eight variants with predicted splicing impact (Table 2).

**Table 2.** ***In silico* splicing predictions and minigene assay results for variants predicted to affect splicing.**

|  |  |  |  | **spliceAI 10k [≥0.2\|0.5\|0.8]** |  |  |  |  |  |  |
| **Variant** | **MaxEntScan** | **NNSPLICE** | **SSF** | **Acceptor Gain** | **Acceptor Loss** | **Donor Gain** | **Donor Loss** | **AbSplice [≥0.01\|0.05\|0.2]** | Splice effect | RNA and predicted protein consequences |
|---|---|---|---|---|---|---|---|---|---|---|
| **c.960+5G>C** | -66.3% | -83.2% | -15.4% | 0.00 | 0.01 | 0.00 | 0.96 | 0.31 | Exon10 skipping (100%) | r.(898_960del), p.(Tyr300_Ser320del) |
| **c.1205+2T>C** | -100% | -100% | -15.2% | 0.00 | 0.00 | 0.00 | 0.98 (2) | 0.1 | Exon 12 skipping (100%) | r.(1046_1205del), p.(Glu349Glyfs*20) |
| **c.1392+1del** | -100% | -100% | -100% | 0.00 | 0.00 | 0.80 (-13) | 0.99 (2) | na | Exon 13 skipping (56%)<br>AG (7bp): intron retention (12%)<br>AG (14bp): intron retention (32%) | r.(1206_1392del), p.(Asn403Alafs*31)<br>r.(1392_1393insuacuggg), p.(Gly465Tyrfs*13)<br>r.(1392_1393insuacugggguaugag), p.(Gly465Tyrfs*36) |
| **c.3570+2T>C** | -100% | -100% | -11% | 0.00 | 0.00 | 0.00 | 0.98 (2) | 0.12 | Exon 29 skipping (30%)<br>Both exon 28-29 skipping (44%)<br>Intron retention (20%) | r.(3409_3733del), p.(Val1137Serfs*25) |
| **c.3864+1G>A** | -100% | -100% | -100% | 0.00 | 0.00 | 0.03 | 0.93 (1) | 0.31 | Exon 30 skipping (100%) | r.(3734_3864del), p.(Val1245Aspfs*3) |
| **c.5290G>C** | 97.7% | 180.9% | 0.1% | 0.00 | 0.00 | 0.39 (-5) | 0.03 | 0.025 | No splicing impact | No change observed |
| **c.5431A>T** | -100% | -100% | -100% | 0.01 | 0.01 | 0.80 (2) | 0.14 | 0.039 | Exon 43 skipping (39%)<br>Partial exon 43 skipping (17%)<br>Both exon 42-43 skipping (26%) | r.(5293_5534del), p.(Trp1765Glyfs*52) |
| **c.5816G>A** | -6.7% | 0.2% | 0% | 0.73 (-2) | 0.01 (-41) | 0.00 | 0.00 | 0.068 | Not determined | Not determined |

RNA consequences were inferred from experimentally observed splice products generated in minigene assays. Protein consequences were predicted from the corresponding RNA sequences.

### Minigene Splicing Analysis

Seven of the eight variants predicted to affect splicing yielded interpretable minigene assay results, with the corresponding WT constructs producing the canonical transcript. Six variants demonstrated aberrant splicing patterns (Figure 3, Supplementary Table S5), whereas c.5290G>C showed no detectable alteration in splicing.

**Figure 3.**
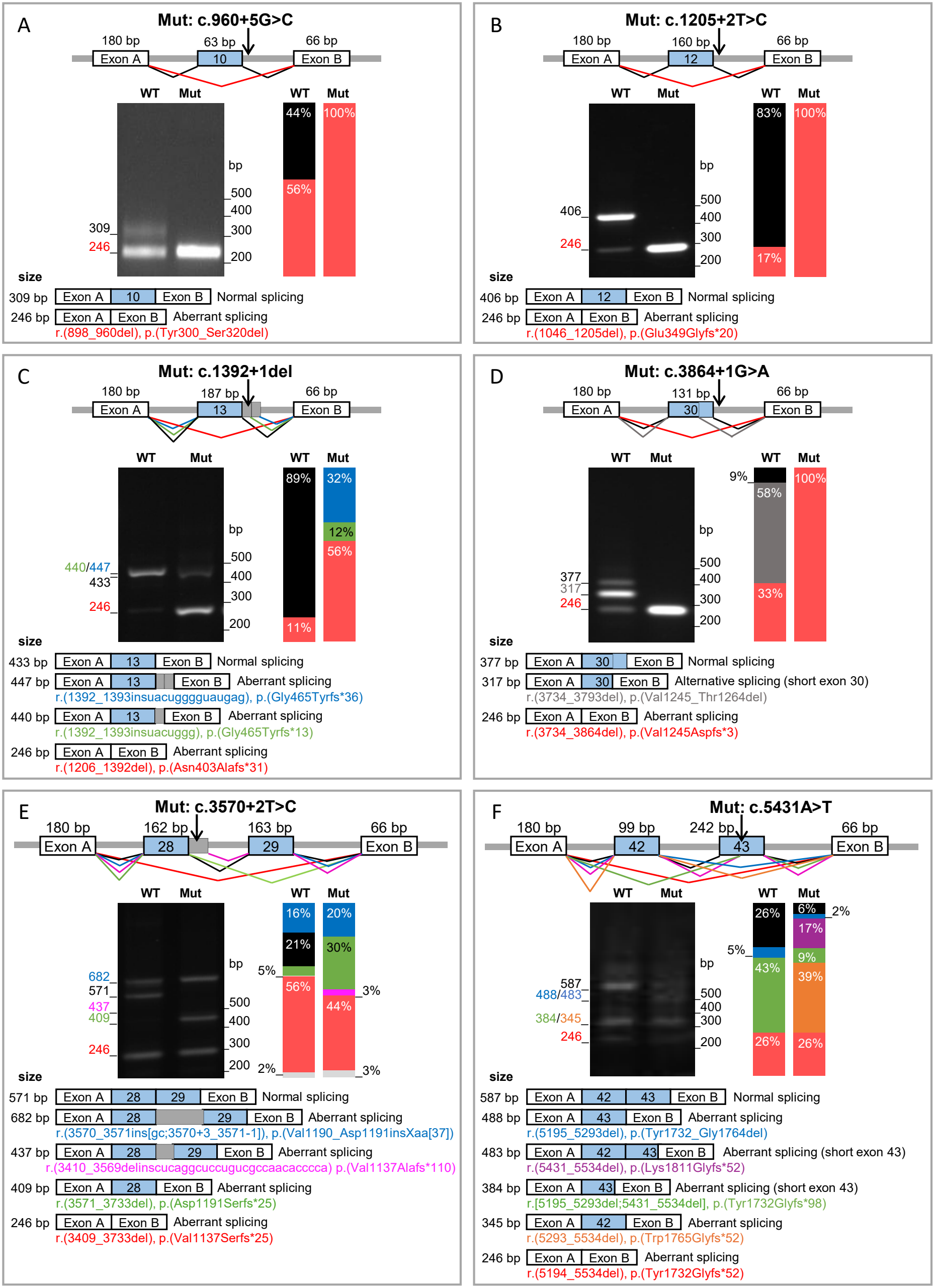
Minigene splicing assays of six splice-altering *OTOF* variants. Top, schematic representations of the minigene constructs and observed splicing events. Middle left, agarose gel electrophoresis of RT-PCR products from wild-type (WT) and mutant (Mut) constructs. Middle right, relative abundances of transcript isoforms determined by fragment analysis. Bottom, schematic representations of the identified transcript isoforms and their predicted RNA and protein consequences. Colors correspond to the respective transcript isoforms across the schematics and quantitative plots. The main splice products are described in the Results section, while additional minor products are shown in the corresponding fragment analysis profiles.

The variants c.960+5G>C, c.1205+2T>C, and c.3864+1G>A resulted in complete skipping (100% of fragments) of exons 10, 12, and 30, respectively, leading to r.(898_960del), p.(Tyr300_Ser320del); r.(1046_1205del), p.(Glu349Glyfs*20); and r.(3734_3864del), p.(Val1245Aspfs*3), respectively (Figure 3A, B, and D).

The deletion c.1392+1del produced predominantly exon 13 skipping, r.(1206_1392del), p.(Asn403Alafs*31) (56% of fragments), with two additional intron retention isoforms (44% combined). These isoforms resulted from the retention of 14 and seven intronic nucleotides (32% and 12% of fragments, respectively), leading to r.(1392_1393insuacugggguaugag), p.(Gly465Tyrfs*36), and r.(1392_1393insuacuggg), p.(Gly465Tyrfs*13), respectively (Figure 3C).

Minigene analysis also demonstrated complete loss of the canonical transcript in the c.3570+2T>C construct (0% vs. 21% in WT), with a concomitant redistribution toward aberrant splice products, particularly an exon 29 skipping fragment, r.(3571_3733del), p.(Asp1191Serfs*25) (30% in the Mut construct, 5% in WT). The fragments lacking both exons 28 and 29, r.(3409_3733del), p.(Val1137Serfs*25), remained the predominant RT-PCR products (44% vs. 56% in WT), while the proportion of an isoform retaining 111 intronic nucleotides increased slightly (20% vs. 16% in WT), resulting in a predicted in-frame insertion of 37 amino acids (Figure 3E).

The nonsense variant c.5431A>T, p.(Lys1811*), substantially reduced the proportion of the canonical transcript (6% vs. 26% in WT), with a concomitant redistribution toward aberrant splice products. The most prominent change was an increase in exon 43 skipping, resulting in r.(5293_5534del), p.(Trp1765Glyfs*52) (39% in the Mut construct, undetected in WT). An additional fragment resulting from partial skipping of exon 43, r.(5431_5534del), p.(Lys1811Glyfs*52), accounted for 17% of RT-PCR products in the Mut construct. The proportion of fragments lacking both exons 42 and 43 remained unchanged (26% in both constructs) (Figure 3F).

These findings demonstrate that the six variants (c.960+5G>C, c.1205+2T>C, c.1392+1del, c.3570+2T>C, c.3864+1G>A, and c.5431A>T) disrupt normal pre-mRNA splicing, resulting in complete loss or substantial reduction of the canonical transcript under the experimental conditions.

Another missense variant with a predicted impact on splicing (c.5290G>C, p.(Gly1764Arg)) showed a splicing pattern comparable to that of the WT construct, with no detectable effect on pre-mRNA splicing under the experimental conditions.

### Structural Mapping of Missense Variants

The three selected human otoferlin missense variants (p.(Val373Gly), p.(Gly1764Arg), and p.(Ala1927Val)) map to the C_2_B domain, C-terminal C_2_G domain, and juxtamembrane (JM) domain linking the C_2_G domain to the transmembrane domain, respectively (Figure 4). Val373 is located within the hydrophobic core of the N-terminal C_2_B domain, in the middle of the β8 strand. Therefore, replacing valine with glycine, which lacks the steric constraints provided by the original hydrophobic side chain, removes hydrophobic packing interactions and increases backbone flexibility, which is predicted to be highly destabilizing (ΔΔG=2.84 kcal/mol, Figure 4A). Gly1764 lines the concave, membrane-facing side of the C_2_G domain. Replacing glycine with a positively charged arginine (ΔΔG=2.04 kcal/mol) would likely disrupt hydrophobic interactions within the C_2_G core and cause steric clashes with neighboring side chains, particularly the closely positioned Tyr1793 (Figure 4B). Finally, the p.(Ala1927Val) substitution maps to the resolved juxtamembrane (JM) region of human otoferlin, where it faces Trp1791 of the C_2_G domain. Because a valine residue can be accommodated at this interface, we predict minor structural consequences for this substitution (ΔΔG=0.53 kcal/mol, Figure 4C).

**Figure 4.**
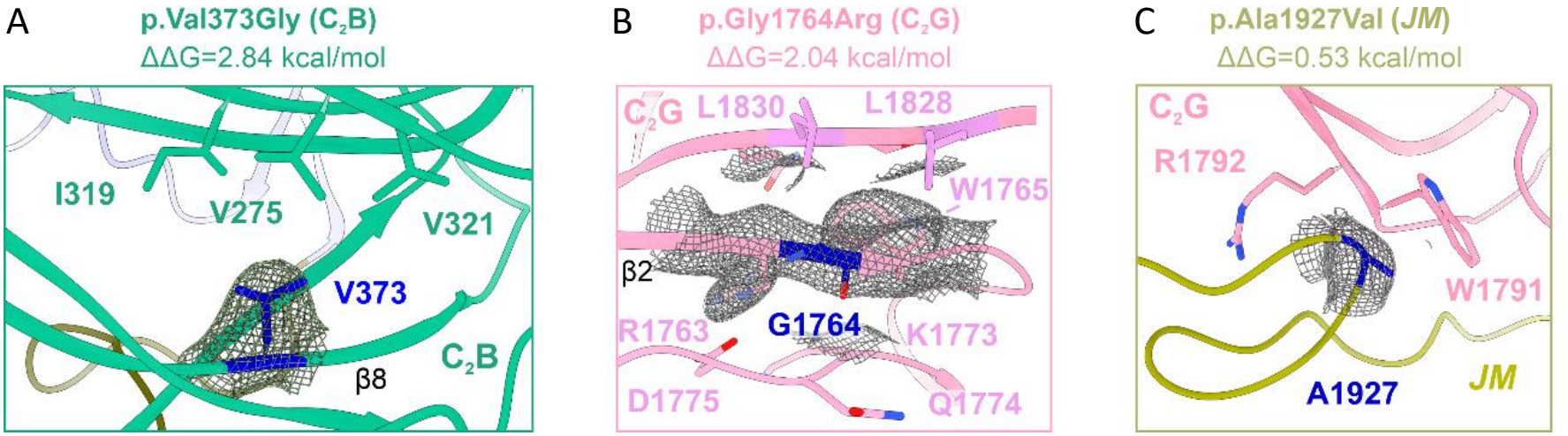
Structural analysis of three selected missense variants in human otoferlin. Structural close-up views of the affected residues mapped onto the nanodisc-bound cryo-EM structure of full-length human otoferlin. (A) Val373 is located within the hydrophobic core of the C₂B domain, in the middle of the β8 strand. Substitution with glycine is predicted to disrupt hydrophobic packing interactions and increase backbone flexibility (ΔΔG = 2.84 kcal/mol). (B) Gly1764 is located on the concave, membrane-facing surface of the C₂G domain. Substitution with arginine is predicted to disrupt hydrophobic interactions within the domain core and introduce steric clashes with neighboring residues, particularly Tyr1793 (ΔΔG = 2.04 kcal/mol). (C) Ala1927 is located within the juxtamembrane (JM) domain at the interface with the C₂G domain, facing Trp1791. Substitution with valine appears to be structurally accommodated at this interface, with minor predicted effects on protein stability (ΔΔG = 0.53 kcal/mol). The C₂B, C₂G, and JM domains are shown in green, pink, and olive, respectively, with the affected residues highlighted in blue. Changes in protein stability (ΔΔG) were predicted using ThermoMPNN.

### ACMG/AMP Variant Classification

Through systematic integration of functional minigene data (PVS1 (RNA)), segregation analysis (PP1), computational predictions (PP3), well-studied functional domain (PM1), and phenotype correlation (PP4) (Abou Tayoun et al., 2018; Walker et al., 2023). We applied ACMG/AMP evidence to all variants (Table 1). Of the 29 distinct variants, 15 (51.7%) were classified as P, 11 (37.9%) as LP, and three (10.3%) as VUS. At the family level, 33 of 36 families (91.7%) had two P/LP *OTOF* alleles, whereas three patients (8.3%) had at least one VUS.

## Discussion

This multicenter study expands the DFNB9 variant spectrum by identifying 29 *OTOF* variants and provides detailed molecular and clinical characterization of 36 affected families across five population backgrounds. In line with prior major contributions to the *OTOF*-associated hearing loss field (Thorpe et al., 2022; Ford et al., 2023), we observed a predominance of early-onset, severe to profound hearing loss and a general absence of statistically robust genotype–phenotype correlations across major variant classes. However, whereas these earlier studies were primarily clinical or epidemiological in scope and a Japanese cohort was characterized by a relatively homogeneous population structure (Iwasa et al., 2022), our international cohort exhibits considerable allelic heterogeneity, including four previously unreported variants. This study is further distinguished by several key features: it includes the largest reported Iranian *OTOF* patient series (to our knowledge) in a single cohort (27 families; 75% of cases), incorporates systematic functional validation using minigene splicing assays, demonstrates significant regional enrichment of non-truncating P/LP variants through formal statistical analysis, provides structural insights for selected missense variants, and applies comprehensive ACMG/AMP variant classification integrating both functional and segregation evidence.

The predominance of Iranian families in our cohort (27/36; 75.0%) reflects our recruitment network centered in Iran and Europe. The high proportion of homozygous genotypes among Iranian families (25/27; 92.6%) is consistent with the high prevalence of consanguinity in this population (Saadat et al., 2004). All three Turkish patients were also homozygous for *OTOF* variants, whereas the European patients and one Brazilian patient, as well as the single Indian patient, had compound heterozygous variants. This population structure limits the generalizability of findings for specific variants. This requires careful interpretation: our cohort primarily comprises a selected hearing loss population from consanguineous Middle Eastern families with *OTOF*-associated hearing loss.

Although severe-to-profound hearing loss predominated across genotype groups, no statistically significant associations were detected between hearing loss severity and variant type or zygosity. However, the modest cohort size, incomplete clinical data, and unequal genotype distribution limited statistical power to detect potential genotype–phenotype associations. Progressive hearing loss was observed in four patients harboring biallelic nonsense or missense variants, further illustrating the phenotypic heterogeneity of *OTOF*-associated hearing loss. These findings are consistent with previous reports documenting atypical phenotypes, including progressive, mild-to-moderate, and temperature-sensitive hearing loss (Ford et al., 2023).

The clinical findings in our cohort further illustrate the phenotypic heterogeneity associated with *OTOF* variants and provide insights into variant-specific genotype–phenotype relationships. Notably, the progressive hearing loss observed in the patient from family 26 with the homozygous p.(Ile1573Thr) variant is consistent with the phenotypic spectrum previously described for this variant (Yildirim-Baylan et al., 2014). However, stable hearing loss has also been documented in an individual with the same homozygous variant (Chen et al., 2024), highlighting phenotypic variability even among individuals with identical *OTOF* genotypes. The patient from family 8, with the previously reported temperature-sensitive variant c.1544T>C, p.(Ile515Thr), *in trans* with c.4981G>A, p.(Glu1661Lys), exhibited TSAS. Identifying the homozygous p.(Ile1573Thr) variant in family 26 further links our clinical observations to experimental evidence showing the functional importance of the C_2_F domain in auditory synaptic transmission.

The distribution of variant types (44.8% missense, 20.7% nonsense, 17.2% frameshift, 17.2% splice-site) reflects the extensive allelic heterogeneity characteristic of DFNB9. Unlike deafness genes such as *GJB2*, where specific recurrent variants account for most cases (Zelante, 1997), no single variant type has previously been established as predominant in *OTOF* (Thorpe et al., 2022; Ford et al., 2023). Nevertheless, notable population-specific founder variants have been described, most prominently the nonsense variant c.2485C>T, p.(Gln829*), which is particularly prevalent in the Spanish population and has been reported as the third most frequent genetic cause of prelingual hearing loss in Spain (Migliosi et al., 2002; Rodríguez-Ballesteros et al., 2008).

The substantial allelic heterogeneity observed in our cohort highlights an important diagnostic challenge, as screening strategies restricted to recurrent variants may have limited diagnostic sensitivity in genetically diverse populations. These findings support comprehensive *OTOF* sequencing rather than targeted screening limited to previously reported recurrent variants.

Systematic analysis of the regional distribution of non-truncating P/LP variants identified significant enrichment within C₂C, the C-terminal segment of C₂F, C₂G, and the JM region. These regions collectively harbored nearly half of the curated non-truncating variants despite representing only approximately one-fifth of the otoferlin protein sequence. This regional clustering is consistent with previously reported variant distributions (Iwasa et al., 2022; Thorpe et al., 2022; Ford et al., 2023; Liu et al., 2023) and provides insights into otoferlin structure–function relationships. Furthermore, the preferential localization of non-truncating relative to protein-truncating variants within the C-terminal segment of C₂F and C₂G highlights the potential susceptibility of these regions to disease-associated amino-acid alterations. The cryo-EM structures of membrane-bound, lipid-free, and lipid/Ca^2+^ free otoferlin highlight the key role of the C_2_F and C_2_G domains in target membrane binding (Chen et al., 2025). Further functional evidence for the important role of these C-terminal C_2_ domains comes from analysis of mouse mutants and viral rescue experiments. Disruption of Ca^2+^ binding to C_2_F (Chen et al., 2023, 2024) abolished IHC exocytosis and auditory brainstem responses. Partial AAV-mediated rescue of IHC exocytosis in *Otof* knockout mice depended on the presence of the C_2_F and C_2_G domains, whereby auditory brainstem responses were not restored likely due to the remaining deficit in SV replenishment (Tertrais et al., 2019). Accordingly, missense variants within these domains may impair Ca²⁺ dependent membrane interaction, or other aspects of otoferlin function, thereby compromising Ca²⁺-triggered SV exocytosis. Indeed, modeling the human p.Ile1573Thr mutation in mice abolished exocytosis and auditory brainstem responses (Chen et al., 2024). Notably, all aforementioned mouse mutants showed otoacoustic emissions supporting the audiological signature of AS.

Complementing these findings, structural analysis of three selected missense variants suggests potential variant-specific molecular consequences. Although non-truncating P/LP variants showed significant enrichment within C₂C, the C-terminal segment of C₂F, C₂G, and the JM region, residue-specific structural analysis provided complementary insights into the potential molecular consequences of substitutions both within and outside these regions, as illustrated by p.(Gly1764Arg), p.(Val373Gly), and p.(Ala1927Val). Collectively, these findings highlight the value of residue-specific structural analysis in distinguishing potential molecular consequences of missense variants beyond their localization within individual protein domains.

However, the distribution of benign and likely benign (B/LB) missense variants in gnomAD v4.1.0 and ClinVar reveals a relative paucity within the C_2_G domain and an absence within the JM region. Although the absence of B/LB variants in the JM region should be interpreted cautiously given its short length (45 amino acids), these observations, together with the enrichment of P/LP missense variants in the C-terminal region and recent structural and functional insights into otoferlin, suggest that specific regions within C_2_G and JM may be particularly susceptible to P missense variation. Further systematic investigation of the distribution of P and benign missense variants, regional missense constraint, and the functional importance of these regions may provide a basis for refining PM1 specifications in future revisions of the ClinGen specification for classification of *OTOF* variants. The contrasting predicted structural consequences of p.(Gly1764Arg) and p.(Ala1927Val) further highlight the importance of considering residue-specific structural environments alongside regional missense constraint. However, potential circularity from the prior use of domain-based evidence to classify P/LP variants should be considered when evaluating these regions for future PM1 specifications.

Unlike non-truncating variants, protein-truncating variants showed no significant regional enrichment across the 22 analyzed protein segments. The distinct regional distributions of these variant classes may reflect differences in their molecular consequences: protein-truncating variants disrupt otoferlin function through nonsense-mediated decay or loss of essential protein regions, whereas the consequences of non-truncating variants may depend more on the structural and functional context of the affected residues. The observation that nearly all patients with biallelic truncating variants exhibited severe to profound hearing loss, with exceptions in families 14 and 28, supports the association between substantial loss of otoferlin function and severe auditory impairment. Truncating variants are expected to impair otoferlin function through nonsense-mediated decay or by producing truncated protein products that lack essential functional domains. However, the occurrence of milder phenotypes in patients with biallelic truncating variants suggests that additional molecular or genetic factors may contribute to phenotypic variability. Interestingly, C₂E showed a significantly lower proportion of non-truncating variants than protein-truncating variants. This contrasting regional distribution suggests differences in the regional tolerance of amino-acid alterations across otoferlin. However, regional mutability, clinical ascertainment, and variant classification biases may also contribute to this pattern and warrant further investigation.

Our study does not rely solely on computational predictions or retrospective classification. Building on previous functional studies (Iwasa et al., 2022; Thorpe et al., 2022; Lin et al., 2025) We systematically evaluated predicted splice-altering variants identified in our cohort using minigene assays, providing direct experimental evidence of their effects on pre-mRNA splicing and informing variant classification. The six splicing variants with experimentally confirmed splice-altering effects (c.960+5G>C, c.1205+2T>C, c.1392+1del, c.3570+2T>C, c.3864+1G>A, and c.5431A>T) are expected to demonstrate complete loss or substantial reduction of the canonical transcript, meeting PVS1 (RNA) criteria.

Critically, functional validation provided additional evidence for a variant initially predicted by computational tools to affect splicing. The missense variant (c.5290G>C, p.(Gly1764Arg)) showed no detectable alteration in splicing under the experimental conditions despite *in silico* splice-altering predictions, highlighting the limitations of computational approaches and the importance of experimental validation, shifting the focus of variant interpretation toward the potential consequences of the amino acid substitution on otoferlin structure and function. A striking finding is that the majority of patients with available data on hearing loss type (17/26; 65.4%) were clinically diagnosed with SNHL without explicit recognition of AS. Given the established presynaptic disease mechanism of *OTOF*-associated hearing loss, this finding suggests potential underrecognition of AS in routine clinical practice.

Failure to recognize AS may have important clinical consequences. Comprehensive audiological assessment, particularly the combined evaluation of otoacoustic emissions and auditory brainstem responses, is essential to distinguish AS from other forms of SNHL and guide appropriate clinical management. Conventional hearing aids may provide limited benefit in AS due to temporal processing deficits, whereas cochlear implantation has proven highly effective for *OTOF*-associated hearing loss (Zheng and Liu, 2020). Furthermore, accurate identification of AS and its underlying genetic etiology is increasingly important for prognostic counseling and patient selection for emerging AAV-mediated gene therapies and approved treatments, such as the *OTOF*-targeted gene therapy lunsotogene parvec-cwha (Otarmeni™, formerly DB-OTO), approved in the USA in April 2026 (Azaiez et al., 1993; Qi et al., 2024; Wang et al., 2026). At the molecular level, establishing a definitive genetic diagnosis requires confirmation of biallelic P/LP *OTOF* variants, highlighting the importance of comprehensive variant analysis and functional validation, particularly for splice-region variants.

### Recurrent Variants and Mutational Mechanisms

The recurrence of several *OTOF* variants across geographically diverse populations suggests that both intrinsic mutational mechanisms and shared ancestral origins may contribute to their distribution. Nine variants were observed in multiple unrelated families. Several occur at CpG (Cytosine–phosphate–guanine) dinucleotides and may reflect mutational hotspots, consistent with the elevated mutation rate at methylated CpG sites (Hodgkinson and Eyre-Walker, 2011). The molecular basis for recurrence at CpG sites is well established, with mutation rates approximately 10-fold higher than at non-CpG sites due to spontaneous deamination of methylated cytosines (Fryxell and Moon, 2005).

A representative example of this mutational mechanism is the variant c.2122C>T, p.(Arg708*), which has been reported across geographically diverse populations, including those in Colombia (Rodríguez-Ballesteros et al., 2008), Algeria (Ammar-Khodja et al., 2015), India (Pandey et al., 2017), and Pakistan (Choi et al., 2009), in addition to three Iranian and one European families in our cohort. Codon 708 contains a CpG dinucleotide, and the C>T transition is consistent with spontaneous deamination of methylated cytosine. Similarly, c.3346C>T, p.(Arg1116*) was identified in three Iranian families and has been reported in Argentinian (Hasbani, 2013), and American patients (Forli et al., 2023).

Recurrence was also observed at the level of individual amino acid residues. Codon 1792 represents a recurrent site of variation, with multiple independent P substitutions observed. We identified c.5375G>A, p.(Arg1792His), previously reported as a Saudi Arabian founder variant (Almontashiri et al., 2018), in one Iranian patient (family 33, homozygous) and one European patient (family 23, compound heterozygous). Additionally, c.5374C>T, p.(Arg1792Cys), a different substitution at the same arginine residue, was found in two Iranian families (31, 32, both homozygous) and one Indian family (27, compound heterozygous). Both substitutions are consistent with CpG-mediated transitions occurring on opposite DNA strands.

Variants previously described as population-specific founder variants were also identified in patients of different ancestral backgrounds. The variant c.5816G>A, p.(Arg1939Gln), extensively reported as a Japanese and Korean founder variant (Matsunaga et al., 2012; Kim et al., 2018), was identified in a homozygous state in Turkish (family 34) and Iranian (family 35) patients. Codon 1939 contains a CpG dinucleotide, and the observed substitution is consistent with a CpG-mediated transition. Emerging evidence suggests that germline mutational spectra, including CpG>TpG transitions, may vary modestly between human populations, with differences reported between European and South Asian ancestries, among others (Narasimhan et al., 2017). However, these represent relative shifts in mutation proportions (Garcia-Salinas et al., 2025) and do not establish population-specific differences in the mutation rates of individual CpG sites.

Taken together, the broad geographic distribution of these *OTOF* variants, the occurrence of distinct substitutions at the same residue, and their occurrence at CpG dinucleotides support the hypothesis of independent recurrent mutational events driven by CpG-mediated mutagenesis. However, shared ancestral origins cannot be excluded, and haplotype analysis would be required to distinguish between these possibilities.

### Limitations

This study has several limitations. First, its retrospective, multicenter design resulted in variable clinical data completeness, ranging from 27.8% for audiometric configuration to 100% for basic demographics. Most audiometric data were obtained at a single time point, limiting assessment of hearing loss progression and the distinction between stable and progressive phenotypes, particularly in individuals with missense variants and temperature-sensitive hearing impairment. In addition, cochlear implant outcomes were not systematically collected or quantified, and speech development was not formally assessed, so genotype could not be correlated with rehabilitation outcomes.

Second, ascertainment bias is present. Recruitment through genetics centers, clinical networks, and a patient registry (Vona et al., 2024) enriched the cohort for families with suspected *OTOF* involvement. The high proportion of Iranian families reflects network concentration and consanguinity rates rather than *OTOF* prevalence. These findings are therefore most applicable to consanguineous Middle Eastern families with suspected genetic hearing loss and should not be used to estimate *OTOF* prevalence in broader or unselected populations.

Third, statistical power was limited by the modest sample size and incomplete clinical data, particularly when stratifying by variant type or zygosity. Larger cohorts with comprehensive longitudinal data are needed to establish robust genotype–phenotype correlations.

Fourth, the genetic testing approaches used over the study period (exome sequencing, genome sequencing, gene panels, and Sanger sequencing) differed in coverage and detection sensitivity, which may have introduced detection bias. These approaches primarily identified variants in coding and flanking intronic regions of *OTOF*, so deep intronic, regulatory, and structural variants may have been missed, potentially influencing the observed variant spectrum.

Fifth, patients with VUS were included on the basis of additional genetic, clinical, or functional evidence, but the molecular diagnosis remains inconclusive in these cases. Associations involving these variants should therefore be interpreted with caution until further evidence establishes their pathogenicity. Segregation analysis was incomplete or pending in 16 families (44.4%), whereas all 20 families that were tested showed appropriate segregation.

Finally, minigene assays provided experimental evidence of variant-induced splice alterations, but the heterologous cellular system and the limited genomic context of the constructs may not fully recapitulate endogenous *OTOF* splicing in cochlear IHCs. Moreover, alternative splicing observed in several WT constructs limits direct extrapolation of relative transcript abundances to physiological conditions. Nevertheless, comparisons between WT and Mut constructs showed variant-specific effects on pre-mRNA splicing.

Regional enrichment analyses used a uniform distribution proportional to protein segment length and did not explicitly account for regional differences in sequence mutability, sequencing coverage, or clinical ascertainment. Furthermore, including variants identified in the present study in the curated compendium precluded independent validation of the observed regional enrichment patterns using the cohort data. Potential circularity arising from the prior application of domain-based evidence in variant classification should also be considered.

## Conclusions

This international study expands the molecular and clinical characterization of 36 families with hearing loss and biallelic *OTOF* variants, identifying 29 distinct variants, including four (13.8%) not previously reported as P/LP. Comprehensive analysis of curated non-truncating P/LP variants revealed significant regional enrichment within C₂C, the C-terminal segment of C₂F, C₂G, and the JM region. Functional characterization of predicted splice-altering variants through minigene assays provided experimental evidence supporting variant classification. Complementary structural analysis revealed distinct predicted effects of missense variants on otoferlin stability and provided residue-specific insights into their potential molecular consequences. Our findings underscore several critical points: (1) *OTOF* exhibits extensive allelic heterogeneity, highlighting the importance of comprehensive genetic testing; (2) functional validation is valuable for interpreting predicted splice-altering variants, particularly when computational predictions alone provide insufficient evidence; (3) comprehensive audiological phenotyping is essential for distinguishing AS from other forms of sensorineural hearing loss, with direct implications for clinical management and genetic counseling; and (4) genotype–phenotype correlations remain incompletely understood.

With the emergence and clinical introduction of *OTOF*-targeted gene therapies, continued international collaboration to collect detailed genetic and phenotypic data will be critical for refining diagnostic strategies, informing patient selection, establishing prognostic frameworks, and improving therapeutic outcomes. This study contributes to that foundation while highlighting the need for further investigation to fully characterize otoferlin biology and translate molecular findings into clinical benefit.

Declarations

### Human Ethics and Consent to Participate

Written informed consent for participation and publication of clinical details and/or clinical images was obtained from the patients and/or their legal guardians.

## Data Availability

The variants have been submitted to ClinVar (submission ID: SUB16687162).

## Ethics Approval

The study was conducted in accordance with the Declaration of Helsinki and approved by the Ethics Committees of the Medical Faculty of the University of Würzburg (approval numbers 131/21, 226/18 and 46/15), the University of Tübingen (approval number 197/2019BO01), the University Medical Center Göttingen (approval numbers 17/8/22 and 3/2/16), and Mass General Brigham (IRB approval 2015P001528). Informed consent was obtained from all participants or their caregivers. All samples and records were pseudonymized before any experimental or analytical procedures were performed. The research was conducted in accordance with all ethical regulations.

## Clinical Trial Number

The registry supporting this study has been registered in ClinicalTrials.gov under ID NCT05946057 (Vona et al., 2024).

## Author Contributions

D.O., M.Z., M.A., A.R., N.Cha., A.H., M.A.H.H., K.L., S.B., O.B., I.K., B.C.A.M., T.A., P.J., F.P., A.C.H.H., R.K.T., J.O., R.M., M.M., H.G., N.S., S.L.C.P., N.E., H.D., D.A.S., C.C.M., R.M.-N., T.H., and E.G.K. recruited families and collected clinical information. E.K. and D.O. contributed to collecting Supplementary Table S3 data. R.A.I. contributed to variant classification and data visualization. N.S. and T.M. contributed to clinical discussions. D.O., F.J., H.A., M.C., F.B., and N.B. performed splicing assays and validation. D.O., M.Z., M.A., A.R., L.N.M.V., N.Cha., A.H., M.A.H.H., K.L., S.B., O.B., I.K., R.H.C.L., M.S., M.D., H.B., T.A., P.J., F.P., J.O., N.Chr., S.L.C.P., R.M.N., D.M., H.H., and B.V. contributed to genetic studies and validation. C.C., H.C., and T.M. performed missense variant modeling. D.O. wrote the original draft. B.V. conceived and supervised the study. All authors read and approved the manuscript.

## Data Availability

The data supporting the findings of this study are provided in the manuscript and its supplementary materials. The OTOF variants identified in this study have been submitted to ClinVar (submission ID: SUB16687162). Additional data may be made available upon reasonable request to the corresponding author, subject to applicable ethical approvals, patient consent, and data protection regulations.

## Acknowledgements

We thank the families for participating and sharing relevant information. We thank Dayana Warnecke at the Department of Molecular Neurobiology, Max Planck Institute for Multidisciplinary Sciences, and Sabine Buth at the Institute for Auditory Neuroscience, University Medical Center Göttingen, for excellent technical support. We thank professionals of Divisão de Educação e Reabilitação dos Distúrbios da Comunicação da Pontifícia Universidade Católica de São Paulo, São Paulo, Brazil for clinical evaluation. This work was supported by the Center for Rare Hearing Disorders at the Center of Rare Diseases Göttingen (ZSEG).

## Appendices

### Supplementary Document 1 Patient registry questionnaire

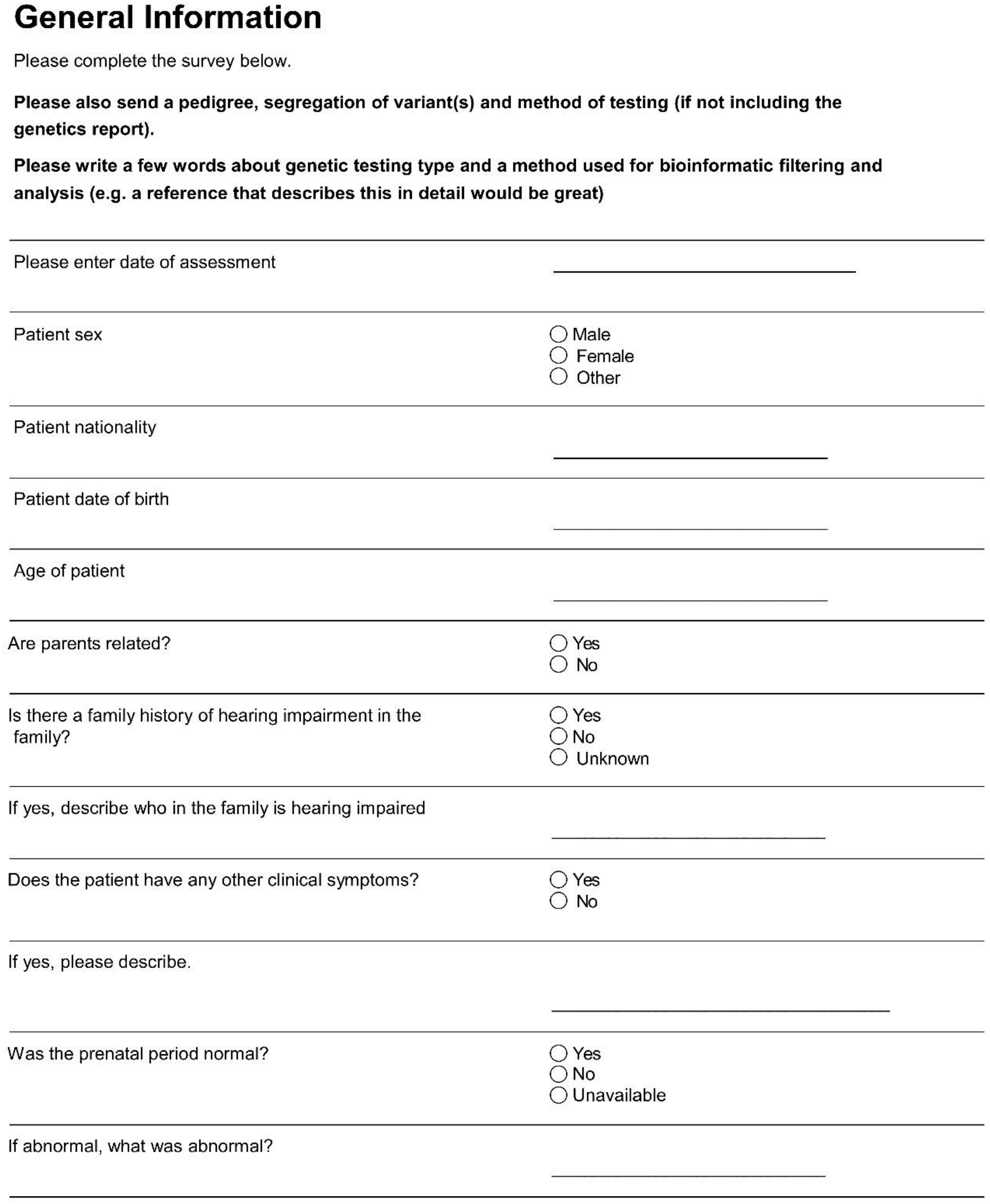

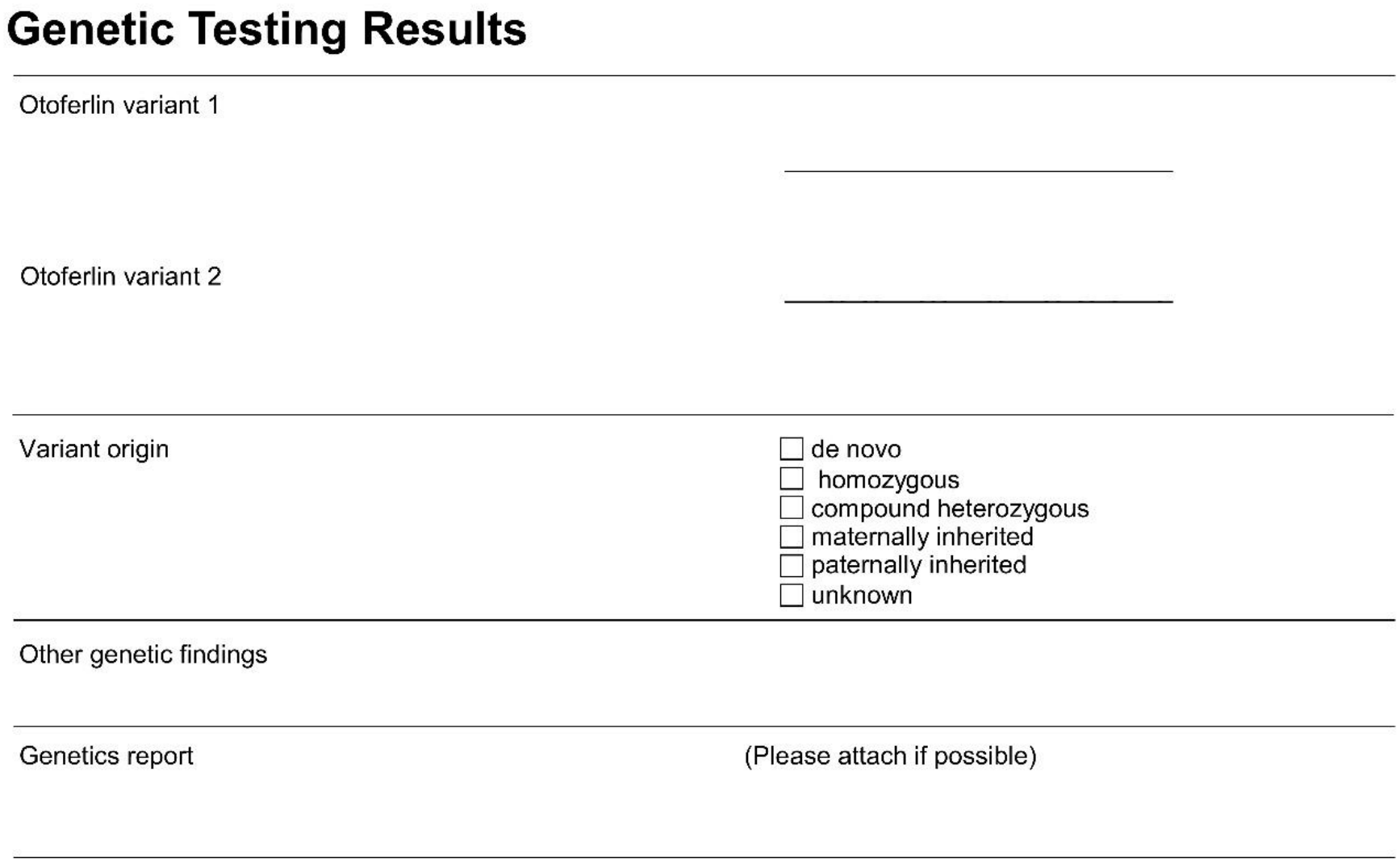

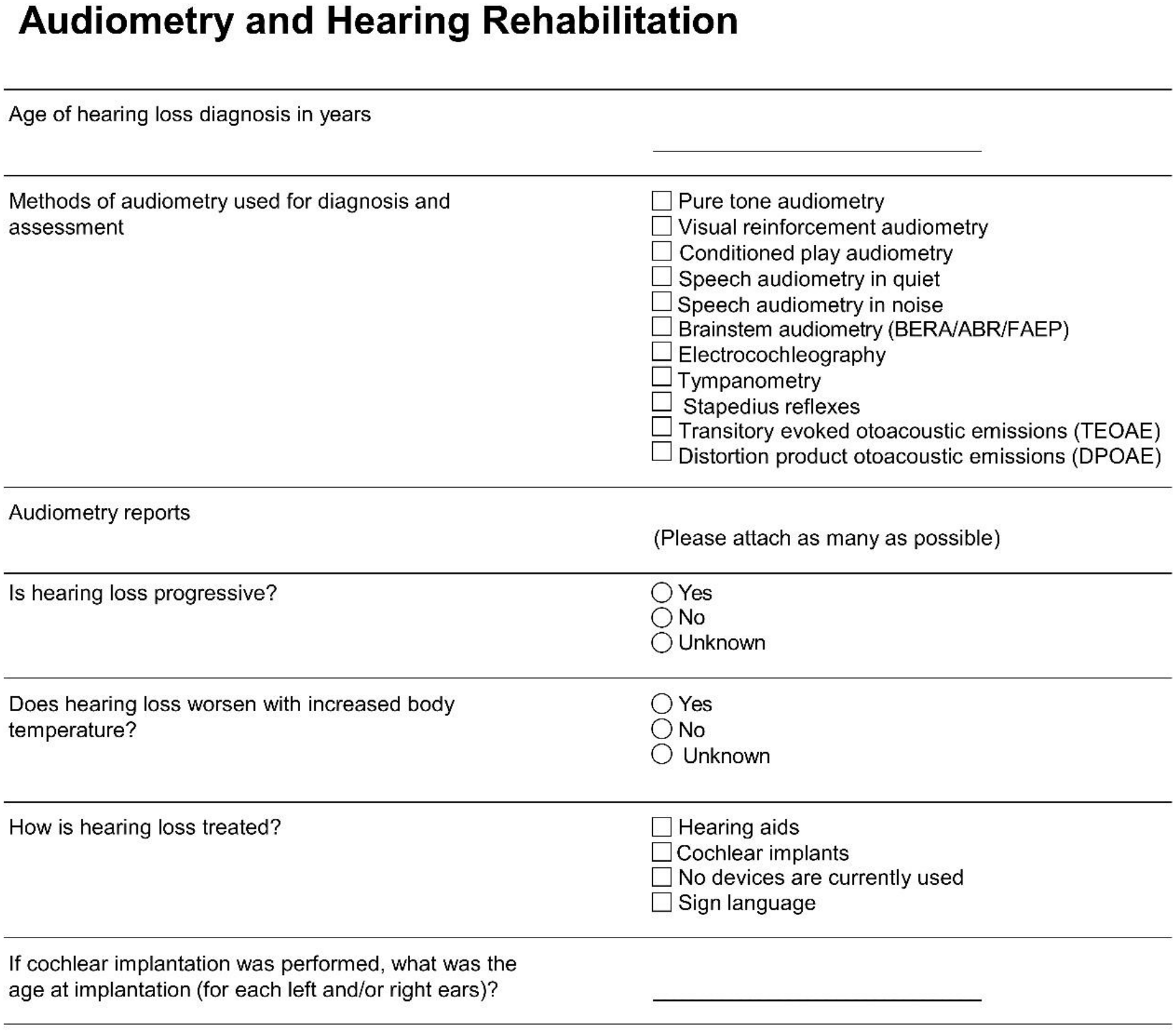

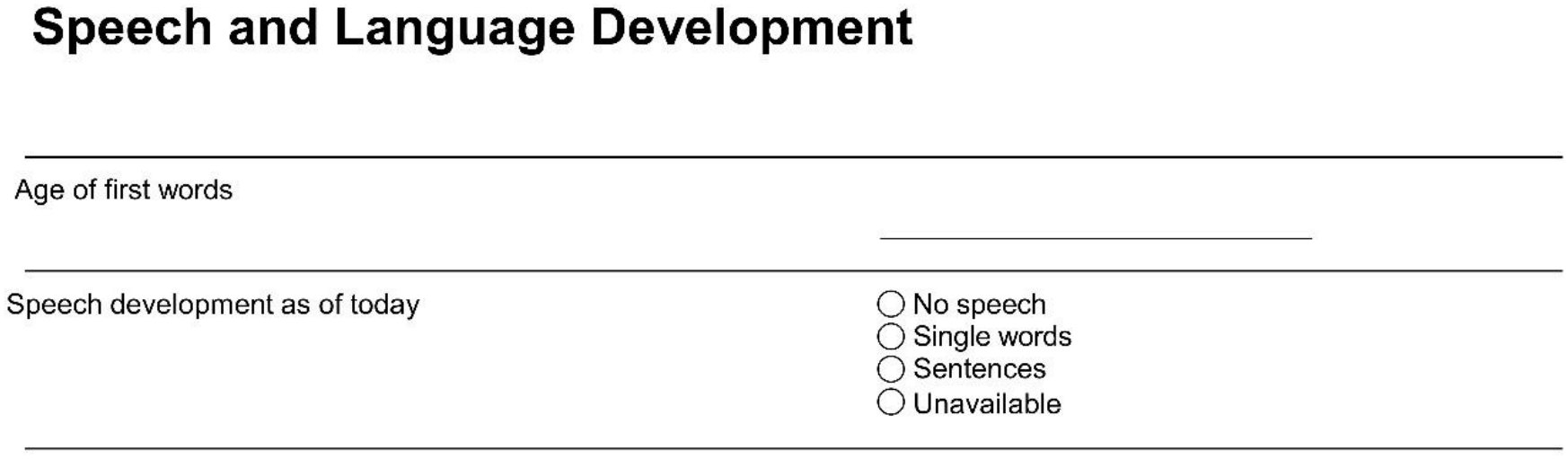

**Supplementary Table S1.**
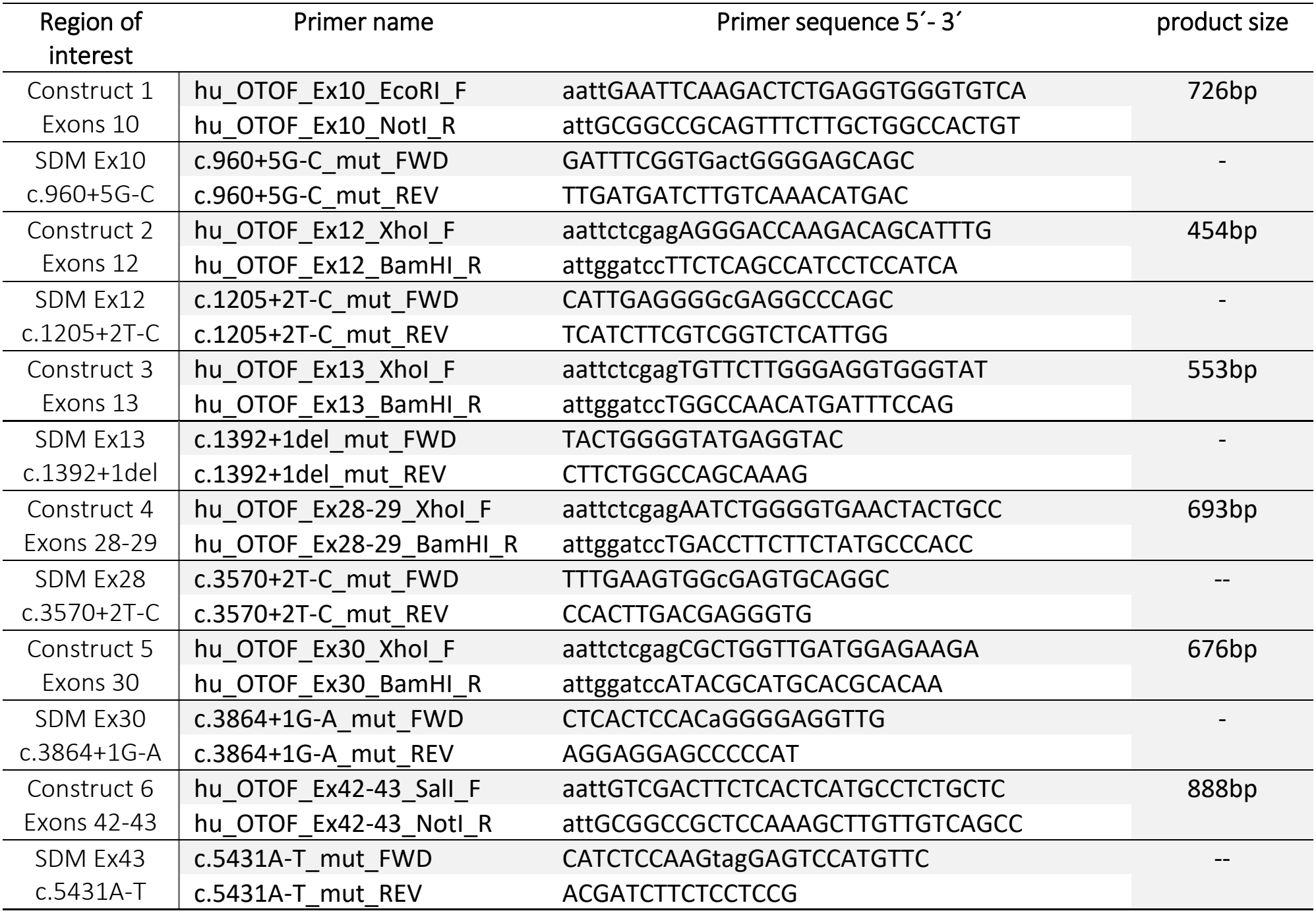
Minigene assay primers.

**Supplementary Table S2.**
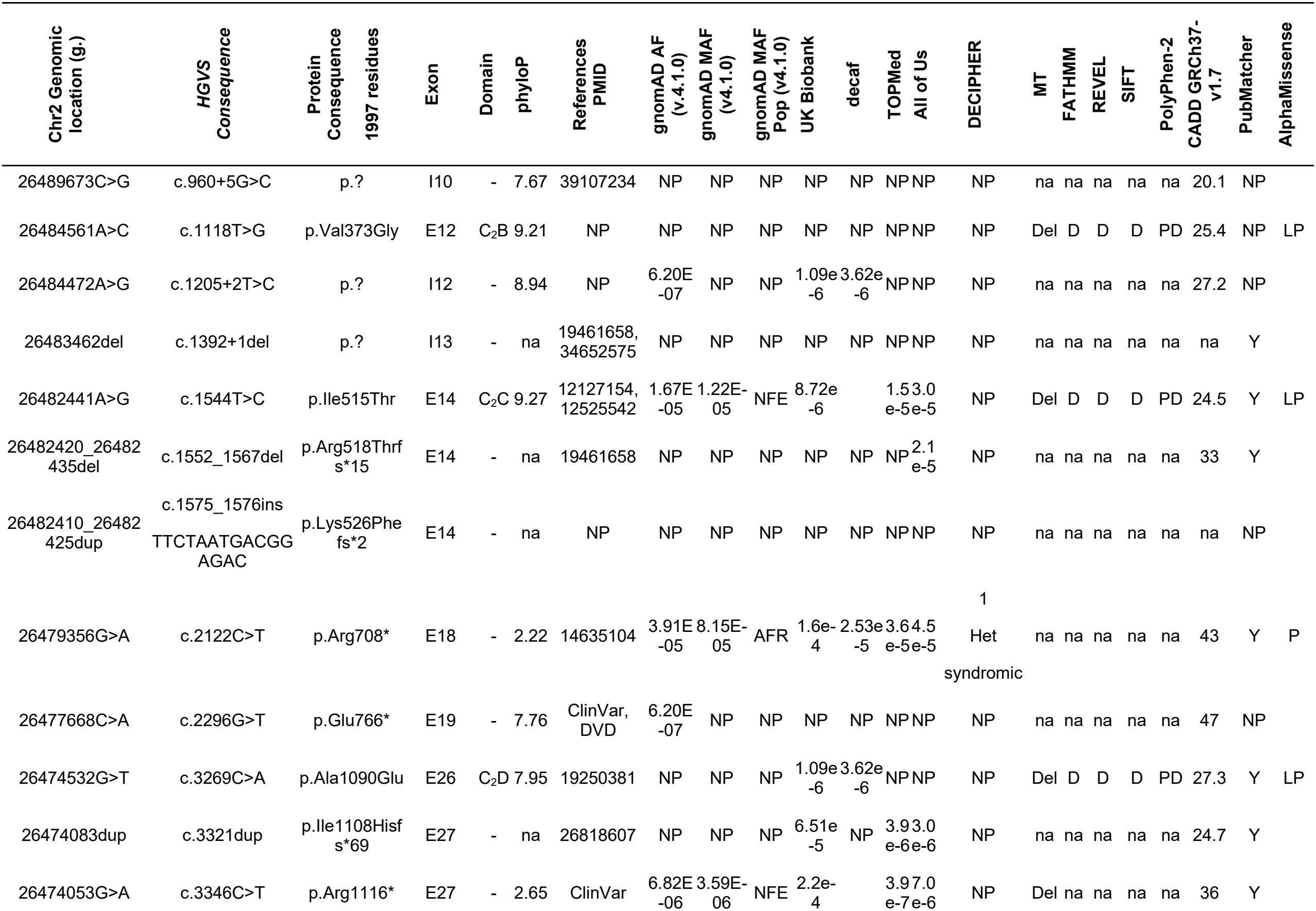
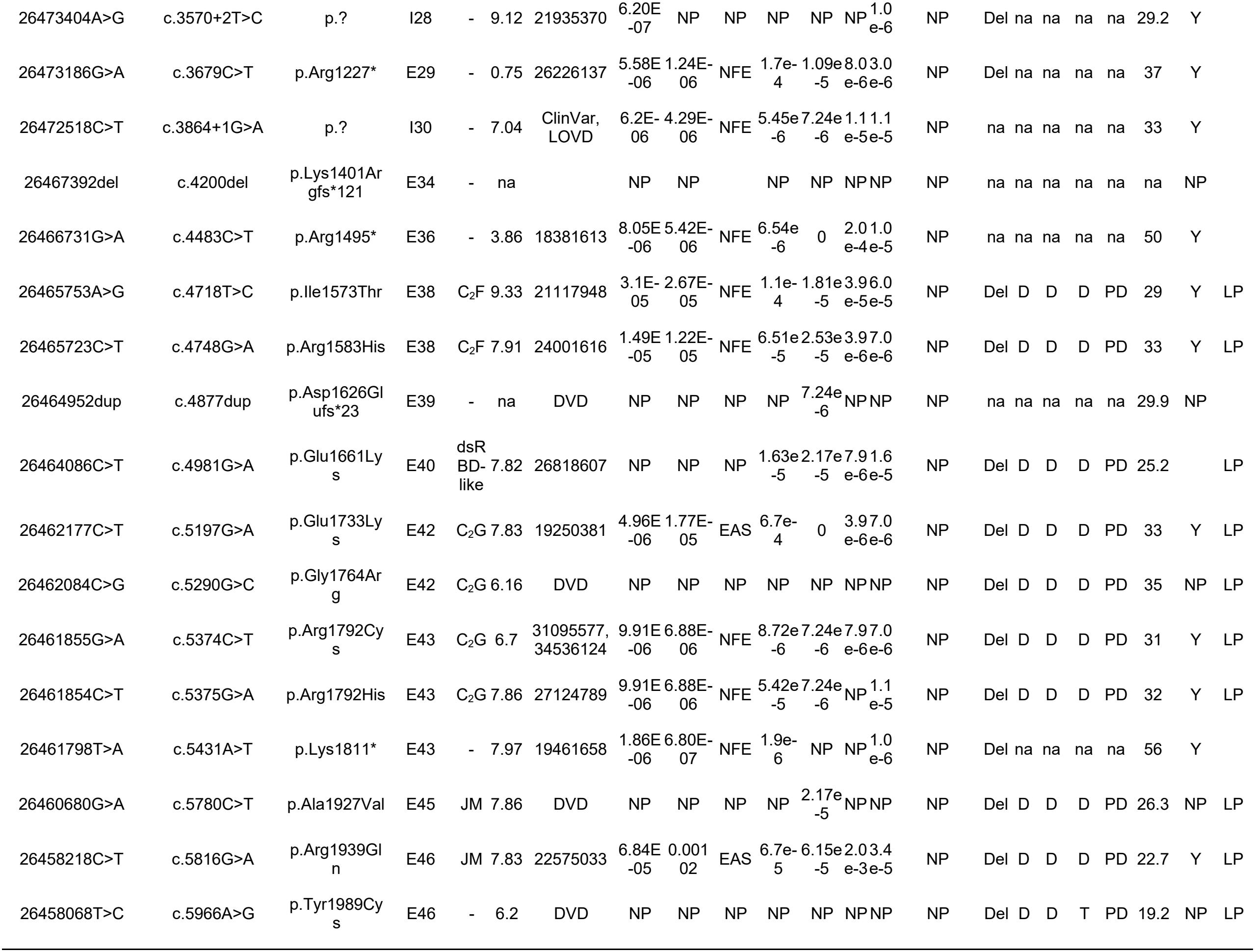
expanded details of the OTOF variants described in this cohort.

**Supplementary Table S5.** Overview of the percentage of fragment analysis amplicons.

| **Variant** | **Amplicon size (bp)** | **Splicing event** | **Predicted RNA / protein consequence** | **WT (%)** | **Mut (%)** |
|---|---|---|---|---|---|
| **c.960+5G>C** | 309 | Normal | – | 44 | 0 |
|  | 246 | Aberrant (exon 10 skipping) | r.(898_960del), p.(Tyr300_Ser320del) | 56 | 100 |
| **c.1205+2T>C** | 406 | Normal | – | 83 | 0 |
|  | 246 | Aberrant (exon 12 skipping) | r.(1046_1205del), p.(Glu349Glyfs*20) | 17 | 100 |
| **c.1392+1del** | 433 | Normal | – | 89 | 0 |
|  | 447 | Aberrant | r.(1392_1393insuacugggguaugag), p.(Gly465Tyrfs*36) | 0 | 32 |
|  | 440 | Aberrant | r.(1392_1393insuacuggg), p.(Gly465Tyrfs*13) | 0 | 12 |
|  | 246 | Aberrant | r.(1206_1392del), p.(Asn403Alafs*31) | 11 | 56 |
| **c.3864+1G>A** | 377 | Normal | – | 9 | 0 |
|  | 317 | Alternative (short exon 30) | r.(3734_3793del), p.(Val1245_Thr1264del) | 58 | 0 |
|  | 246 | Aberrant | r.(3734_3864del), p.(Val1245Aspfs*3) | 33 | 100 |
| **c.3570+2T>C** | 682 | Aberrant | r.(3570_3571ins[gc;3570+3_3571-1]), p.(Val1190_Asp1191insXaa[37]) | 16 | 20 |
|  | 571 | Normal | – | 21 | 0 |
|  | 437 | Aberrant | r.(3410_3569delinscucaggcuccugucgccaacacccca), p.(Val1137Alafs*110) | 0 | 3 |
|  | 409 | Aberrant | r.(3571_3733del), p.(Asp1191Serfs*25) | 5 | 30 |
|  | 246 | Aberrant | r.(3409_3733del), p.(Val1137Serfs*25) | 56 | 44 |
|  | n.a. | Unassigned fraction | – | 2 | 3 |
| **c.5431A>T** | 587 | Normal | – | 26 | 6 |
|  | 488 | Aberrant | r.(5195_5293del), p.(Tyr1732_Gly1764del) | 5 | 2 |
|  | 483 | Aberrant (short exon 43) | r.(5431_5534del), p.(Lys1811Glyfs*52) | 0 | 17 |
|  | 384 | Aberrant (short exon 43) | r.[5195_5293del;5431_5534del], p.(Tyr1732Glyfs*98) | 43 | 9 |
|  | 345 | Aberrant | r.(5293_5534del), p.(Trp1765Glyfs*52) | 0 | 39 |
|  | 246 | Aberrant | r.(5194_5534del), p.(Tyr1732Glyfs*52) | 26 | 26 |

Relative abundance of each RT-PCR product detected by fragment analysis of the minigene splicing assays for six *OTOF* splice-site variants (Wild-type (WT) and mutant (Mut) constructs).

